# Developing and harmonising codelists for multi-database studies: A scalable application of the VAC4EU CodeMapper platform

**DOI:** 10.64898/2026.12.24.26371415

**Authors:** Sima Mohammadi, Judit Riera-Arnau, Benedikt F H Becker, Carlos E Durán, Cristina Rebordosa, Joan Fortuny, Alejandro Arana, Vera Ehrenstein, Anna Girardi, Giulia Hyeraci, Giuseppe Roberto, Vjola Hoxhaj, Constanza L Andaur Navarro, Lia Gutierrez, Andrea V Margulis, Taylor Aurelius, Denise E Morris, Samantha Martin, Daniel Weibel, Miriam C J M Sturkenboom

## Abstract

**Background:** Multi-database pharmacoepidemiologic studies require rapid and reproducible semantic harmonisation of study variables across healthcare data sources. In Europe, diverse medical vocabularies and non-standardised local coding practices complicate this process.

**Objectives:** To describe a scalable workflow for developing and semantically harmonising clinical codelists across heterogeneous healthcare coding systems within the Vaccine Monitoring Collaboration for Europe (VAC4EU).

**Methods:** VAC4EU conducts distributed analyses to generate real-world evidence on vaccines using the ConcePTION common data model. Structured Event Definition Forms (EDFs) specify clinical definitions and analytical roles (e.g., outcomes, exposures, covariates) for study variables, which are operationalised through codelists and algorithms. CodeMapper software facilitates code retrieval across medical vocabularies using the Unified Medical Language System (UMLS). Non-UMLS vocabularies can be integrated through lexical or ontology-based mapping. Study-specific folders support adaptation and traceability. Concepts and codes are classified as Narrow, Possible, or Exclude according to the study definition and intended use. Codelists undergo dual clinical review, expert adjudication, and quality control before finalisation and export for study implementation. Study-specific adaptations and review decisions are documented through version control and audit trails to support transparency and reuse.

**Results:** By July 2026, 970 semantically harmonised codelists had been created and reviewed through an iterative, structured workflow, now fully integrated and managed within CodeMapper. Across 34 studies, these comprised 316 outcomes (e.g., obstetric, neurological, cardiac, and vascular conditions), 394 covariates (e.g., infectious and immune-related comorbidities), 158 medicines, 46 vaccines, and 56 codelists to identify pregnancy through structured healthcare records. Overall, 41 coding systems were mapped to the concepts, including 20 represented in UMLS and 21 non-UMLS systems.

**Conclusion:** The VAC4EU semantic harmonisation workflow using CodeMapper transforms a clinical concept into a machine-readable codelist for a study script using a governed, auditable process. Expert review, automated updating, and machine-readable outputs enable rapid, transparent, and scalable multi-database studies.

## INTRODUCTION

Multi-database studies aim to generate real-world evidence (RWE) from routinely collected real-world data (RWD) to evaluate the benefits and risks of treatments in clinical practice ^1–3^. The research question is translated into a study protocol that specifies the study population with inclusion and exclusion criteria, exposures, outcomes, and covariates. These protocol specifications must subsequently be translated into operational definitions that can be implemented across the participating data sources ^2^. Because healthcare databases are created for administrative or clinical purposes rather than research, these operational definitions must be adapted to the information available in each data source while remaining aligned with the study protocol ^4,5^.

A clinical definition establishes the intended meaning of a condition or event. Operationalisation connects the definition specified in the protocol to the records available in healthcare data sources. Codelists identify relevant records within the coding systems used by participating databases ^6^, and algorithms specify how those records are combined and interpreted to identify a phenotype ^7^. Algorithms may incorporate diagnoses, medicines, procedures, laboratory results, or temporal relationships between records ^7^. The resulting phenotype is then linked to the relevant protocol-defined study variable and anchored in relation to the study’s reference date and assessment window.

Pharmacoepidemiologic research has increasingly moved towards distributed multi-database studies based on a common protocol, common data model, and centrally developed analytical programs ^1,8–10^. Implementation of a common study protocol across heterogeneous data sources requires both syntactic and semantic harmonisation. Syntactic harmonisation standardises the structure and format of data, commonly through a Common Data Model (CDM), whereas semantic harmonisation addresses differences in medical vocabularies and local recording practices so that equivalent clinical concepts can be represented consistently across data sources ^9,11–14^. A common data structure therefore needs to be complemented by explicit definitions and appropriate code selection across different vocabularies to support consistent implementation of the protocol-defined variables across participating data sources. Several CDMs are used in pharmacoepidemiologic research, with different approaches to structural and semantic harmonisation ^15^. These approaches include the Observational Medical Outcomes Partnership (OMOP) CDM and the ConcePTION CDM ^15^. In the OMOP CDM, source codes are mapped to Standard OMOP Concept sets during data transformation. In the ConcePTION approach, semantic harmonisation is conducted at the study level through database-specific codelists and shared analytical programmes ^16^. The workflow described in this paper supports this study-level approach by linking documented clinical definitions to reviewed codelists across the coding systems used by participating data sources.

Semantic harmonisation is complicated by heterogeneity across coding systems and differences in data provenance. Vocabularies used for diagnoses, procedures, tests, and medicines vary in scope, hierarchy, granularity, purpose, and release schedule ^10,14^. These differences can affect whether a protocol-defined clinical concept can be represented with comparable specificity across databases ^17^. National adaptations and local systems add further variation; for example, Denmark uses the “Sundhedsvæsenets Klassifikations System” (SKS) extension of the International Classification of Diseases, 10th Revision (ICD-10) ^18^. Coding systems and source-specific vocabularies also change over time as codes are introduced, modified, or retired^19,20^.

Reproducibility also requires documentation of how codelists were developed and why particular codes were selected. Evidence indicates that codelists and the methods used to develop them are often incompletely reported, limiting their reproducibility and reuse ^21^. For example, a review of 450 original research articles using electronic medical records found that, among eligible studies, only 19 (5.1%) published complete clinical codelists, while another 32 (8.6%) indicated that the lists were available upon request ^22^. Different studies may use substantially different codes for the same clinical condition, which can alter cohort composition and affect study results and their comparability ^23^. Although repositories have made sharing codelists easier, the codes alone do not document how a list was created, reviewed, revised, or adapted for a particular research question ^21^. Recent methodological work has therefore emphasised the need for software-supported processes that record codelist development, review, version history, and reuse ^24^.

The EU-ADR project proposed the use of the Unified Medical Language System (UMLS) as a common semantic layer for mapping clinical concepts across databases ^25^. Building on this work, the ADVANCE project developed CodeMapper as an open-source application for the semi-automatic identification and alignment of diagnostic codes ^26^. The Vaccine Monitoring Collaboration for Europe (VAC4EU) subsequently adopted and extended the platform ^27^. As its use expanded, VAC4EU required an integrated workflow for documenting clinical definitions, reviewing codelists, managing revisions, and adapting existing lists to new studies. The previous version of CodeMapper supported the identification of clinical concepts and creation of codelists across coding systems, while other activities required for codelist review, quality checks, and maintenance were performed in separate environments (Supplementary Figure 1) ^28^.

## OBJECTIVES

The resulting workflow was designed to support the FAIR (Findable, Accessible, Interoperable, and Reusable) principles which aim to enhance the discoverability, transparency, and reproducibility of the codelists ^29,30^. This study describes the VAC4EU semantic harmonisation workflow implemented within CodeMapper for developing, reviewing, maintaining, and reusing clinical codelists across heterogeneous healthcare coding systems. It also characterises the scale of implementation, vocabulary coverage, and codelist reuse across VAC4EU studies.

## METHODS

### Overall workflow design

The VAC4EU workflow supports the development of study-specific codelists through a structured process that begins with a documented clinical definition and proceeds through concept identification, code selection, clinical review, quality control, and version management. Reviewed and approved codelists are subsequently exported for implementation in the study’s analytical pipeline. Figure 1 presents the ten steps of the workflow.

**Figure 1.**
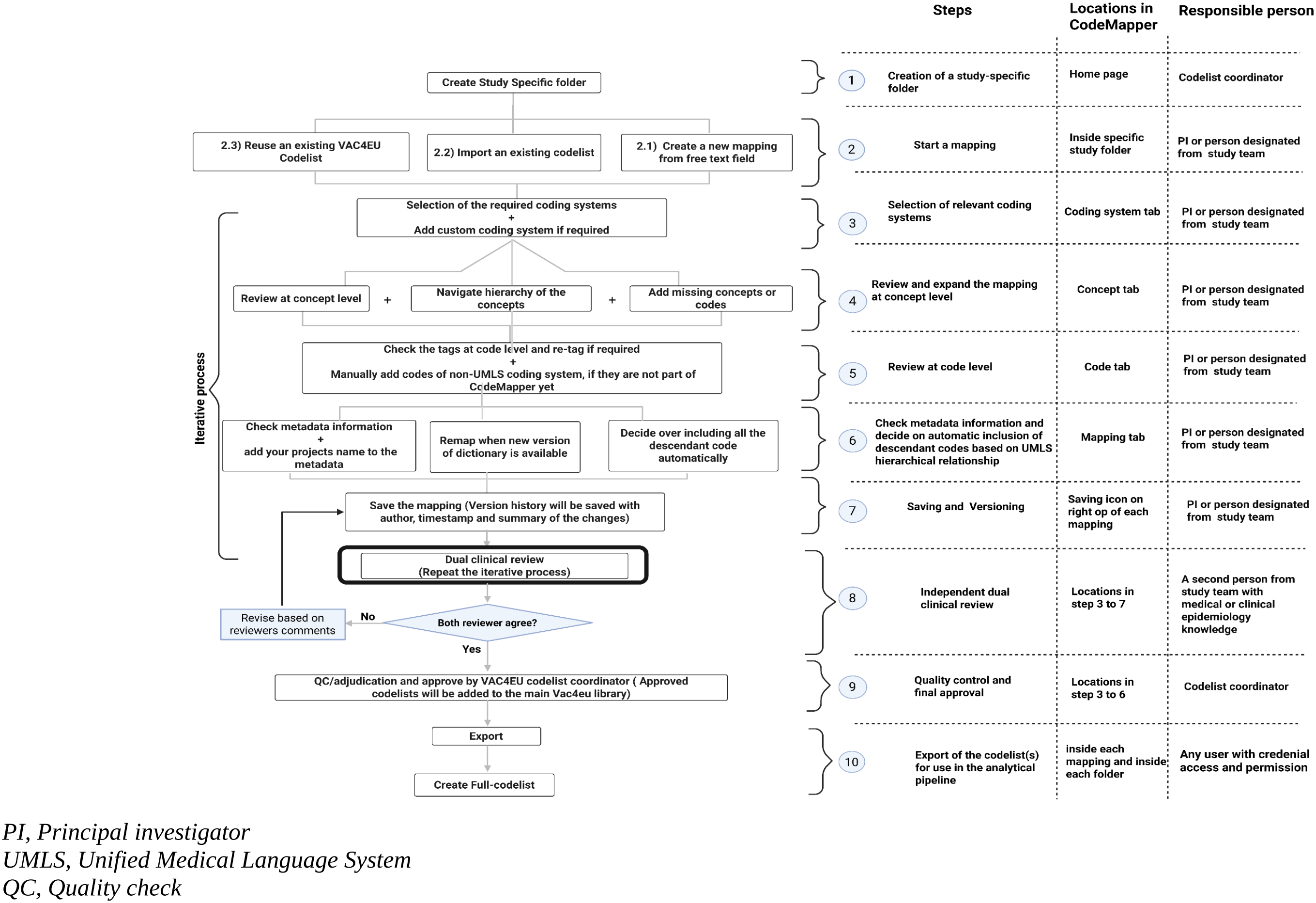
Overview of the VAC4EU semantic harmonisation of codelist workflow

CodeMapper is a secure web-based platform that requires authenticated user credentials (https://codemapper.vac4eu.org/). The source code is publicly available through the VAC4EU GitHub repository under the Affero GPL-3.0 License (https://github.com/VAC4EU/Codemapper). All application data and medical vocabularies are stored in a database on the server. CodeMapper uses a Java/J2EE backend, an Angular-based web interface, and a PostgreSQL database for storing application data and medical vocabularies.

A multidisciplinary Codelist Task Force supports the workflow. Members include the Codelist Coordinator, clinicians, pharmacoepidemiologists, ontologists, and data experts. Uncertainties are referred to the task force for decision-making. Members of the task force and principal investigators of participating studies agree that codelists developed through this process can be made accessible to other authorised CodeMapper users, enabling their inspection and potential reuse in subsequent studies. The Codelist Coordinator monitors completion of the required review steps, supports consistent application of the agreed procedures, and facilitates resolution of disagreements between reviewers. A glossary of the terminology used throughout this paper is provided in Annex 1. A codelist is a collection of codes selected from one or more coding systems to represent a clinical condition, event, treatment, or other study variable in routinely collected healthcare data. Within CodeMapper, a mapping is a structured object containing the clinical definition, associated concepts and codes, and relevant metadata from which a codelist can be exported. CodeMapper organises each mapping into four tabs that support different stages of codelist semantic harmonisation. The “Coding System” tab allows users to select the coding systems required for a codelist. The “Concept” tab displays candidate clinical concepts, their UMLS identifiers, and available hierarchical relationships. The “Code” tab displays the individual codes associated with the selected concepts across the selected coding systems and supports code-level review. The “Mapping” tab contains the codelist version and associated metadata, supporting traceability. Mappings are organised in a flat folder structure to support controlled access per folder. Access and editing permissions within CodeMapper are managed through three user roles to support controlled access: Owner, Editor, and Reviewer. An “Owner” manages a study folder, including user permissions, and has full editing rights. An Editor can create and modify mappings within the folders. A Reviewer can only inspect mappings and provide comments. This role-based governance defines who can modify mappings and who can change them. Figure 1 shows the VAC4EU semantic harmonisation workflow, which consists of ten main steps.

#### 1) Creation of a study-specific folder

CodeMapper currently contains three central codelist libraries. These cover diagnoses, medicinal products, and components of the pregnancy algorithm. The central libraries comprise codelists that have undergone clinical review and quality control and are available for reuse. These libraries are managed and curated by the VAC4EU Codelist Coordinator, who oversees their organisation and maintenance. The study team requests a study-specific folder from the Codelist Coordinator. The team uses this folder to create and adapt codelists. Within the folder, mappings can be searched, sorted alphabetically, or filtered using their metadata. The study principal investigator or a designated study team member can reuse and adapt codelists from the central libraries for study-specific requirements while preserving the original mapping and its provenance.

#### 2) Start a mapping

A mapping in CodeMapper can be initiated through three routes: (1) creating a new mapping from text, (2) importing an external codelist, or (3) adapting an existing CodeMapper mapping. All routes begin with the completion of an Event Definition Form (EDF). The EDF links the definition to the relevant study variable in the protocol and describes the condition, event, medicine, or medicine class to be identified. It records diagnostic features, synonyms, and inclusion and exclusion criteria, and may also include relevant tests, procedures, published codes, and identification algorithms together with their sources ^31^. The EDF is stored in CodeMapper together with the mapping. Each codelist is assigned a structured name comprising four elements: (1) organ/system class, based on the VAC4EU classification of clinical conditions, inspired by the WHO ICD-10 classification; (e.g., “C” for cardiac, “V” for vascular, and “N” for neurological conditions) ^32^, with the complete taxonomy provided in Supplementary Table 1; (2) the concept’s acronym or abbreviation, e.g., “HF” for Heart Failure; (3) codelist type, indicating its role in the study (“AESI” for events specified as study endpoints in the protocol, “COV” for covariates, and “PrA” for pregnancy algorithm components); (4) the last component is the full name of the clinical concept or event, e.g., “Acute Heart Failure”.

##### 2.1) Route 1: Create a new mapping using free text

To create a new mapping from the EDF, CodeMapper uses Peregrine. Peregrine is a natural language processing (NLP) concept-recognition tool, which parses the entered text and identifies candidate concepts in UMLS. The resulting Concept Unique Identifiers (CUIs) are presented to the user and can be accepted or rejected.

##### 2.2) Route 2: Import an existing codelist

The second route for codelist creation allows an existing codelist developed outside CodeMapper to be imported and reviewed. The user selects “Create”, assigns the codelist a structured name, and then uploads the codelist as a CSV file containing the required columns (coding_system, concept, code, code_name, tags, event_abbreviation, type, system). CodeMapper checks the imported entries and flags discrepancies, which may reflect incorrect entries or differences in vocabulary versions. It also suggests additional UMLS-linked codes. The third route allows reuse of an existing codelist (Figure 2).

**Figure 2.**
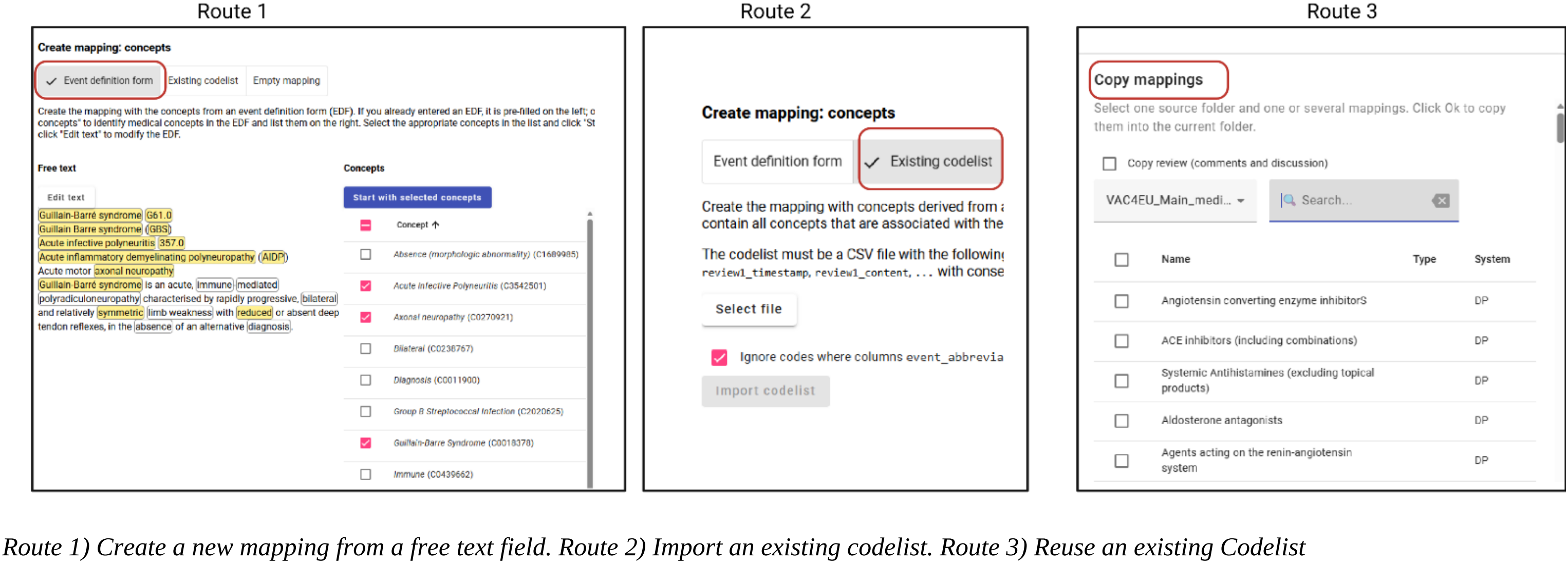
Three routes for initiating a mapping in CodeMapper. *Route 1) Create a new mapping from a free text field. Route 2) Import an existing codelist. Route 3) Reuse an existing Codelist*

##### 2.3) Route 3: Reuse and existing codelist

Users can copy an existing mapping from a central library or another study folder. The study team checks its suitability for the new protocol and adapts the definition, concepts, codes, and tags where needed.

#### 3) Selection of the relevant coding systems

After the initial concept set has been created, the study team selects the coding systems required for the participating data sources. The team checks which vocabulary versions occur in each participating dataset. They select the corresponding versions where available to minimise errors arising from vocabulary-version discrepancies. CodeMapper can retrieve codes from vocabularies represented in the configured UMLS release, such as International Classification of Diseases, 9th Revision, Clinical Modification (ICD-9-CM), International Classification of Diseases, 10th Revision (ICD-10), Systematised Nomenclature of Medicine Clinical Terms (SNOMED CT), International Classification of Primary Care (ICPC), and Anatomical Therapeutic Chemical Classification System (ATC). Some participating data sources use national adaptations or local coding systems that are not represented in UMLS, including the Danish ICD-10 extension and the MEDCODEID vocabulary used by CPRD Aurum. The updated CodeMapper supports integration of these non-UMLS vocabularies into the platform through existing cross-vocabulary mappings provided by vocabulary developers (e.g., MEDCODEID mappings to SNOMED CT UK or Read Code Version 2). Lexical matching and vocabulary hierarchies provide additional mechanisms for identifying candidate associations. These associations undergo quality control and human review. Codes that cannot be linked to UMLS concepts remain available within the imported vocabulary and can be retrieved through keyword searches. If a data source uses a local coding system that has not yet been integrated into the CodeMapper backend, the study team can use the “custom coding system” option to manually add the local coding system’s name and its identifier and manually add codes to that coding system (Figure 3).

**Figure 3.**
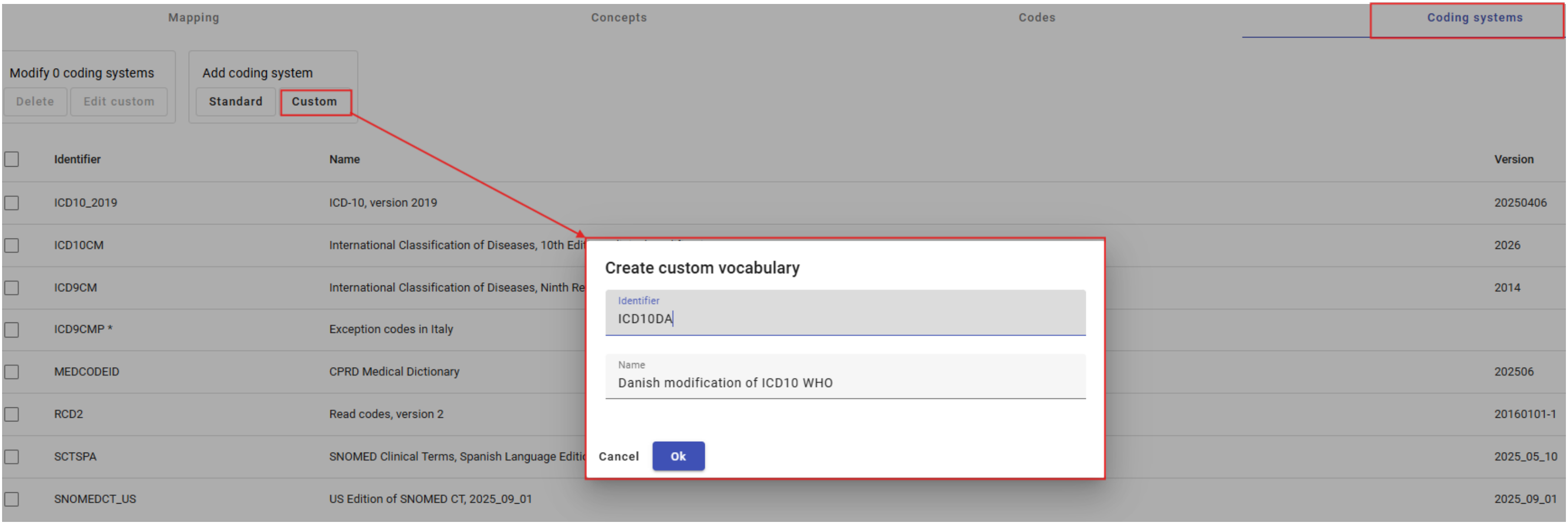
Defining a custom coding system

#### 4) Review and expand the mapping at concept level

After the required vocabularies have been selected, the user assesses the proposed concepts for clinical relevance and specificity in the Concepts tab. Broader and narrower concepts can be explored through the parent–child relationships displayed in CodeMapper (Figure 4). Clinical reviewers within the study team assign specific tags to each concept based on their relevance to the clinical definition and the variable’s role in the study. CodeMapper uses three tag categories: Narrow, Possible, and Exclude. Reviewers assign one of three tags to each concept. “Narrow” indicates that a concept closely matches the EDF. “Possible” indicates that the concept may represent the event of interest but has lower specificity or greater uncertainty regarding its alignment with the EDF. “Exclude” indicates that the concept or code does not meet the intended definition. Excluded entries are retained to document the decision. Tagging decisions may differ depending on the study objective. For example, when identifying incident outcomes, reviewers generally prioritise specificity and codes indicating a history or chronic stage of a condition may be classified as Possible. The same codes may be considered Narrow when identifying prevalent conditions or covariates. Another example is the identification of type 1 diabetes. Codes for unspecified diabetes may be classified as Possible because they do not distinguish between diabetes types. Alternatively, a broader case-identification strategy may include unspecified diabetes codes as Narrow within a composite phenotype algorithm that applies additional criteria, such as medication use and diagnostic history, to improve differentiation between diabetes types. CodeMapper does not execute these algorithms because CodeMapper does not work with patient-level data. The rationale for these decisions, including any additional criteria required for case identification, should be documented in the EDF. In general, tagging decisions may be guided by established clinical case definitions, such as those developed by the Brighton Collaboration ^33^ or other published definitions considered appropriate by the study team and should be cited in the EDF. At this stage of the review, the concept-level tag will be assigned to all codes under that concept automatically, providing a consistent decision at the concept level. However, coding systems differ in structure, granularity, and scope, and codes linked to the same concept may differ in the level of specificity and therefore require subsequent code level review (Step 5).

**Figure 4.**
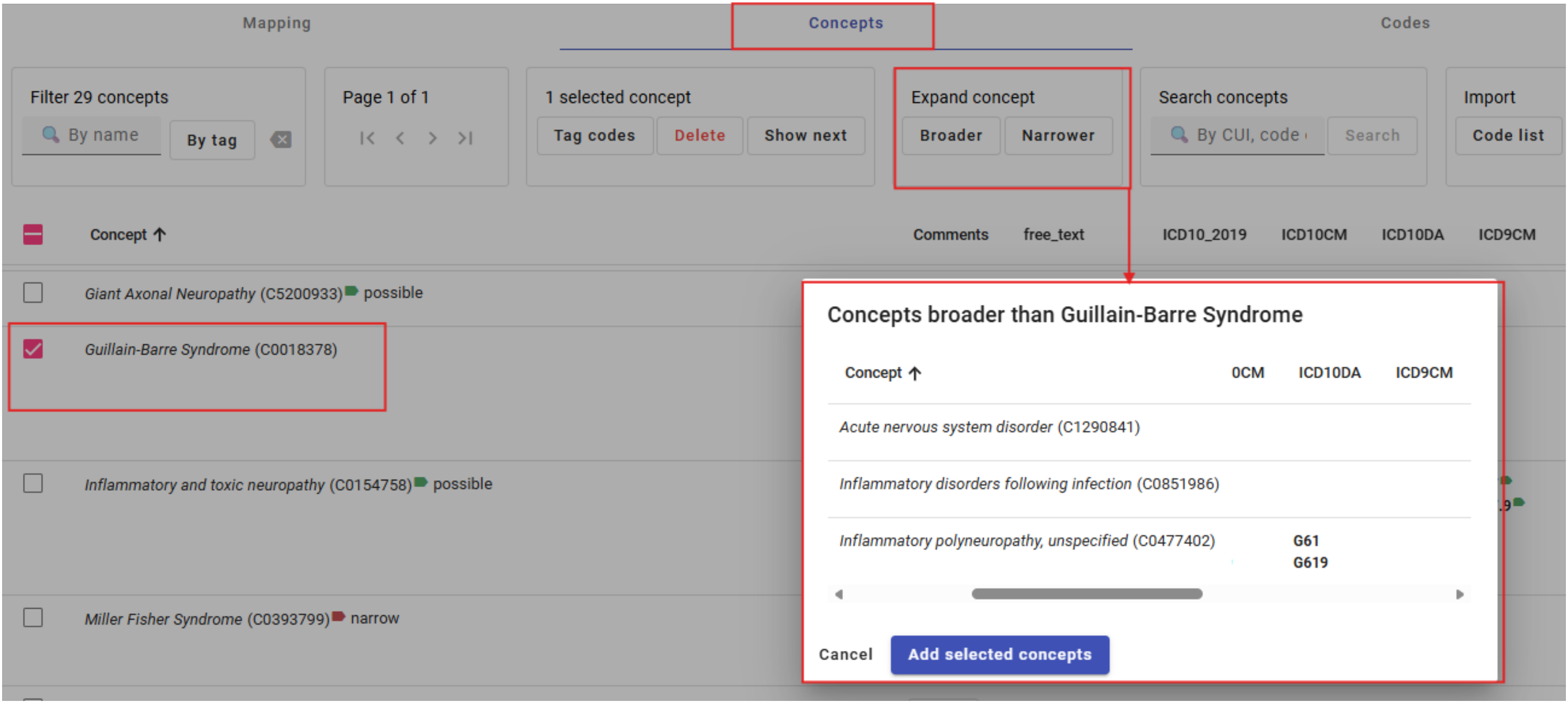
Illustration of concept refinement in CodeMapper and navigating the concepts hierarchy

#### 5) Review at code level

Codes initially inherit their concept’s tag. The editor reviews each code and changes its tag where needed. Final code-level tags determine selection for analysis. Codes classified as Narrow are selected for primary study implementation according to the EDF and intended analytical use. Codes classified as Possible may be incorporated into sensitivity analyses using broader definitions, where appropriate. This classification is intended to support consistent code selection and manage uncertainty in the operationalisation of study variables. Tagging rules are discussed within the VAC4EU Codelist Task Force, and the rationale for decisions is recorded in the mapping comments. As explained above, when a mapping is initiated in import mode, CodeMapper identifies similar or equivalent codes in other vocabularies. These suggested codes initially appear as “disabled,” visually indicated with strikethrough. They are not incorporated into the mapping until a user explicitly enables and tags them. After a coding system has been defined (Step 3), users can also add individual codes using the “Custom” option in the Code tab. For each custom code, the user manually enters the code identifier and code description and links it to the appropriate concept within the mapping. Custom coding systems and codes are explicitly labelled as “Custom” by showing an asterisk (*), allowing reviewers to distinguish locally added entries from codes retrieved through UMLS and to retain their provenance (Figure 5).

**Figure 5.**
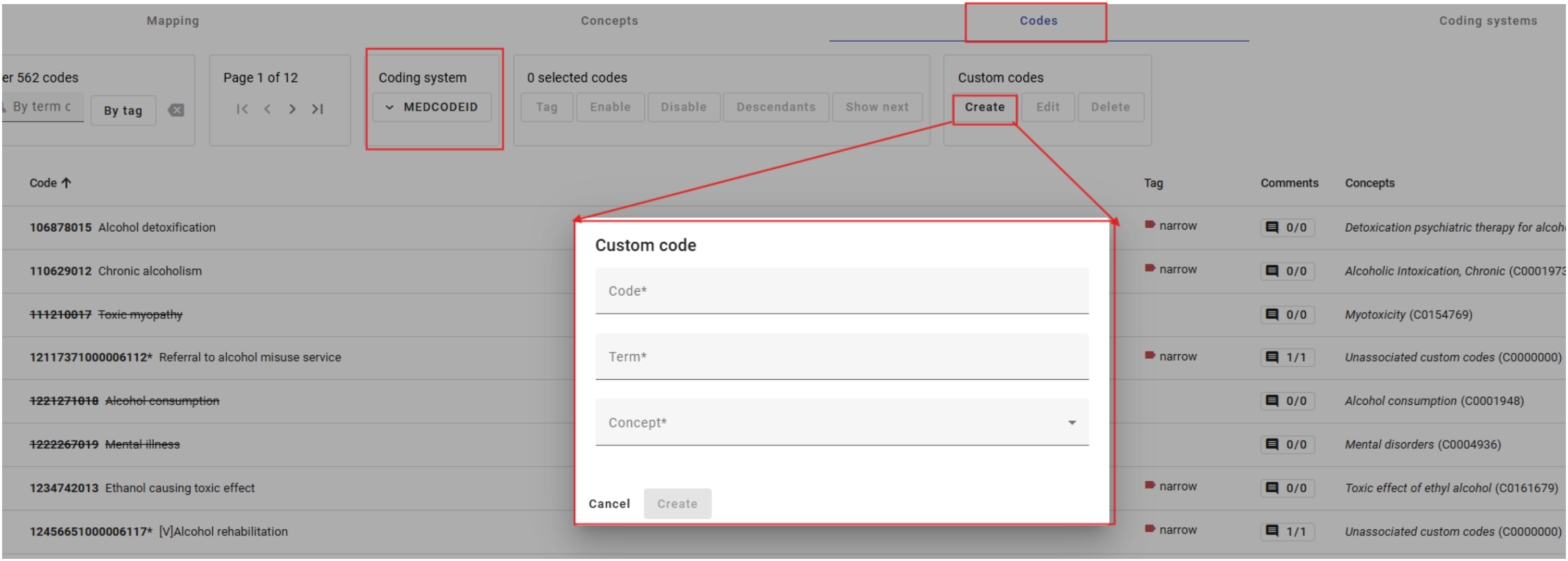
Manual addition of local codes to a CodeMapper mapping when the corresponding coding system

#### 6) Check metadata, decide on inclusion of descendant codes, and remap

Three main functions are available in the Mapping tab of CodeMapper. First, users check the mapping metadata. This includes the name, description, study association, and EDF. Second, CodeMapper supports the automatic inclusion of descendant codes in hierarchical coding systems. Users may enable automatic inclusion of descendant codes. Their suitability depends on the clinical definition and intended use. Third, The Remap function updates concept–code associations using a newer UMLS release. Codes no longer available in the updated vocabulary are retained as custom codes to preserve historical code coverage. Reviewers assess the resulting changes to determine whether the updated mapping remains consistent with the EDF and intended analytical use.

#### 7) Version control, clinical review, and approval

Any modification, including adding or removing concepts or codes, changing tags, or editing metadata, must be saved with a brief description of the changes. Each saved revision includes a description of the changes. CodeMapper records the author and date. Previous versions remain available for download. Once a mapping has been prepared in CodeMapper, two clinical experts review the mapping. The first reviewer assesses concept coverage, code selection, and tags against the EDF. The second reviewer subsequently reviews the mapping with visibility of the first reviewer’s assessments and evaluates the same aspects against the EDF. Differences between the two reviews are discussed with a third medical expert. Decisions are recorded in the mapping comments. Users with Editor or Owner permissions can copy a mapping from the central library into their study-specific folder and adapt it to the study protocol. New mappings developed in project folders may be proposed for inclusion in the central library. Before approval, the VAC4EU Codelist Coordinator checks whether tags have been applied consistently within and across vocabularies, whether disabled code suggestions have been assessed, and whether the selected Narrow codes are appropriate for the intended use. Any issues identified during this review must be resolved through discussion with the Codelist Task Force before the mapping is added to the central library. Only users who have received CodeMapper training and possess appropriate clinical and pharmacoepidemiologic expertise are permitted to create, modify, or approve codelists.

#### 8) Export and integration with analytical pipelines

After a mapping has been reviewed and approved by the study team, the codelist can be exported for use in the study’s analytical pipeline. CodeMapper generates CSV files with one row per code. Exported fields include coding system, code, code name, concept, concept name, tag, system, and the codelist’s name. A separate metadata file is available for download, containing the codelist identifier, the coding systems used and their respective versions, and information on whether automatic inclusion of descendant codes is enabled. The exported codelists are input files for the study’s phenotype algorithms. The analytical pipeline applies the required clinical and temporal rules. The resulting phenotypes are then anchored to the protocol-defined time windows. These operations take place outside CodeMapper.

### An example of the workflow

The following example illustrates the mapping of Bell’s palsy as an outcome in a post-vaccination neurological safety study. The EDF defined Bell’s palsy as an acute, idiopathic, peripheral facial nerve palsy in adults, excluding traumatic, congenital, and perinatal forms. The EDF listed synonyms such as “acute peripheral facial paralysis” and “idiopathic facial nerve paresis,” and provided seed ICD-9-CM (351.0) and ICD-10 (G51.0) codes from published literature. The study team entered these terms into CodeMapper using free-text mode. The tool identified concepts such as “Bell’s palsy,” “facial paralysis,” and “facial nerve disorder.” The reviewer assessed the suggested concepts and retained those relevant to the EDF. The reviewer identified the coding vocabularies and corresponding versions used by the participating data sources, based on the study requirements. These included ICD-9-CM, ICD-10-CM, SNOMED CT, MedDRA, and ICPC. The reviewer tagged “Bell’s palsy” as Narrow. “Facial paralysis” was tagged as Possible because it represented a broader presentation. Non-specific nerve disorder terms were tagged as Exclude. The reviewer documented the tagging decision in the comments field. Each code was then reviewed against the EDF. Inherited tags were changed where needed. After the mapping was completed, it underwent dual clinical review. Disagreements were documented, adjudicated, and resolved. The final mapping was versioned, approved by the codelist coordinator, and exported both as an individual mapping and as part of the full export for the project. Annex 2 presents the exported Bell’s palsy codelist.

Table 1 compares CodeMapper functionality in 2020 and 2026. It describes the intended methodological contribution of each functionality.

**Table 1.** Comparison of CodeMapper functionalities in 2020 and 2026 and their intended methodological contributions.

| **Features** | **2020** | **2026** | **Intended methodological contribution** |
|---|---|---|---|
| Creation of a study-specific folder |  | × | Reusability, adaptability |
| A field within each mapping to store EDF |  | × | Transparency |
| Search and filtering option within each folder and also within each mapping |  | × | Findability |
| Map the concept of interest to a UMLS concept unique identifier using the Peregrine NLP system | × | × | Efficiency |
| Selection of relevant coding system | × | × | Interoperability |
| Map non-UMLS or local coding systems to UMLS using lexical similarity and ontology-based mapping, with QC and human review |  | × | Interoperability, Efficiency |
| Review concepts and codes and add comments |  | × | Accuracy; transparency |
| Dual independent review process |  | × | Accuracy |
| Remap when a new coding-system version is available |  | × | Efficiency, adaptability |
| Versioning |  | × | Transparency |
| Quality control | × | × | Accuracy |
| Export in CSV |  | × | Interoperability |

*EDF, Event Definition Form*
*NLP, Natural language Processing*
*UMLS, Unified Medical Language System*

To assess implementation scale, we counted codelists developed and reviewed through the workflow. To evaluate their reuse across VAC4EU studies, we calculated a codelist reuse index for each clinical category, separately for outcome and covariate codelists. The index was calculated by dividing the total number of uses of codelists within each category by the number of unique codelists in that category. It represents the average number of times each codelist was used across participating studies, with higher values indicating more frequent reuse. This methodological study did not involve the collection, processing, or analysis of patient-level data; therefore, ethical approval was not required.

## RESULTS

### Codelist library scale and composition

By July 2026, the VAC4EU central library contained 970 codelists that had been reviewed and approved. These codelists included 316 outcomes, 394 covariates, 158 medicines, 46 vaccines, and 56 pregnancy-algorithm codelists ^34^. The same clinical concept may be reviewed separately as an outcome codelist and as a covariate codelist, and is counted independently within each category. Among studies supported by VAC4EU ^35–53^, outcome codelists most frequently covered obstetric and neonatal, neurological, immune-mediated, and cardiovascular conditions (Table 2). Covariate codelists most frequently represented tests and procedures, infectious diseases, lifestyle and demographic characteristics, neurological conditions, and immune-mediated conditions (Table 3).

**Table 2.** Frequency of conditions (grouped by organ system) as outcomes used across 34 projects.

| **System category** | **Number of codelists<br>(n=316)** |
|---|---|
| Pregnancy, puerperium and perinatal | 86 |
| Neurological and nervous system diseases | 32 |
| Immunity diseases | 27 |
| Cardiac diseases | 25 |
| Digestive tract diseases | 22 |
| Infectious diseases | 16 |
| Vascular diseases | 16 |
| Musculoskeletal, joints and connective tissue diseases | 15 |
| Tests and procedures | 15 |
| Blood and hematopoietic diseases | 12 |
| Endocrine, metabolic or nutritional diseases | 8 |
| Respiratory or lung diseases | 6 |
| Genitourinary diseases | 6 |
| Sensory organs disorders | 6 |
| Mental or behavioural diseases | 5 |
| Skin diseases | 5 |
| Oncology | 2 |
| Healthcare settings admissions | 1 |
| Lifestyle and demographics | 0 |
| Others* | 11 |

*\*Others: Comprises miscellaneous conditions not fitting the predefined disease categories. The conditions include death, genetic disorders, nutritional disorders, pain syndromes, conditions related to disability, and signs and symptoms*

**Table 3.** Frequency of conditions (grouped by organ system) as covariates used across 34 projects.

| **System category** | **Number of codelists (n=394)** |
|---|---|
| Tests and procedures | 71 |
| Infectious diseases | 46 |
| Lifestyle and demographics | 29 |
| Neurological and nervous system diseases | 24 |
| Immunity diseases | 24 |
| Digestive tract diseases | 23 |
| Endocrine, metabolic or nutritional diseases | 21 |
| Pregnancy, puerperium and perinatal | 18 |
| Cardiac diseases | 16 |
| Genitourinary diseases | 16 |
| Musculoskeletal, joints and connective tissue diseases | 15 |
| Mental or behavioural diseases | 15 |
| Vascular diseases | 14 |
| Healthcare settings admissions | 13 |
| Blood and hematopoietic diseases | 12 |
| Respiratory or lung diseases | 11 |
| Oncology | 10 |
| Skin diseases | 2 |
| Sensory organs disorders | 0 |
| Others* | 14 |

*\*Others: Comprises miscellaneous conditions not fitting the predefined disease categories. The conditions include death, genetic disorders, nutritional disorders, pain syndromes, conditions related to disability, and signs and symptoms*

### Vocabulary coverage

The 970 codelists included codes from 41 coding systems, including 20 vocabularies represented in UMLS and 21 non-UMLS coding systems (Supplementary Table 2).

### Application and reuse across studies

The workflow was used in 34 distinct studies to create, adapt, and reuse codelists. The 25 cardiovascular codelists, designed for study endpoints, were used 135 times across studies, resulting in a reuse index of 5.40 (135/25). This indicates that each cardiovascular codelist was used, on average, 5.4 times. Among outcome categories, cardiovascular conditions had the highest codelist reuse index, followed by neurological disorders (5.28) and blood and coagulation disorders (5.25) (Table 4). Among covariate codelists, the most reused codelists were related to lifestyle and demographic factors (reuse index= 6.14), followed by digestive tract and hepatic diseases (5.70) (Table 5).

**Table 4.** Reuse index of outcome codelists (grouped by organ system) across 34 studies.

| **Organ system** | **Numbers of Codelists (n=316)** | **Total project-level use** | **Codelist reuse index** |
|---|---|---|---|
| **Cardiovascular disease** | 25 | 135 | (135/25) 5.40 |
| **Neurological disorders** | 32 | 169 | (169/32) 5.28 |
| **Blood and coagulation disorders** | 12 | 63 | (63/12) 5.25 |
| **Musculoskeletal** | 15 | 64 | (64/15) 4.27 |
| **Pregnancy and perinatal** | 86 | 331 | (331/ 86) 3.85 |
| **Digestive tract and hepatic diseases** | 22 | 76 | (76/22) 3.45 |
| **Immune-mediated disease** | 27 | 74 | (74/27) 2.74 |

**Table 5.** Reuse index of covariate codelists (grouped by organ system) across 34 studies.

| **Organ system** | **Numbers of Codelists (n=394)** | **Total project-level use** | **Codelists reuse index** |
|---|---|---|---|
| **Lifestyle and demographic factors** | 29 | 178 | (178/29) 6.14 |
| **Digestive tract and hepatic diseases** | 23 | 131 | (131/ 23) 5.70 |
| **Musculoskeletal, joints and connective tissue diseases** | 15 | 81 | (81/15) 5.40 |
| **Cardiovascular disease** | 16 | 83 | (83/16) 5.19 |
| **Immune-mediated disease** | 24 | 107 | (107/24) 4.46 |
| **Neurological disorders** | 24 | 107 | (107/24) 4.46 |
| **Infectious diseases** | 46 | 138 | (138/46) 3.00 |
| **Tests and procedures** | 71 | 142 | (142/71) 2.00 |

## DISCUSSION

This study describes the semantic harmonisation workflow implemented within the VAC4EU CodeMapper platform for multinational pharmacoepidemiologic research. Its application across 34 studies, covering 970 codelists and 41 coding systems, demonstrates the feasibility of developing and maintaining harmonised codelists at scale through a structured workflow. An example is the ACCESS project, which generated background incidence rates for 41 adverse events of special interest (AESIs) across ten European healthcare databases ^36^. These rates were subsequently used by the European Medicines Agency (EMA) in observed-to-expected (O/E) analyses to support the detection and evaluation of emerging vaccine safety signals ^54^. The interpretation of such analyses depends partly on the alignment of case definitions used to identify observed cases and to estimate expected cases. For example, when investigating a potential association between vaccination and myocarditis, diagnostic codes indicating established alternative aetiologies, such as cytomegalovirus-associated or malarial myocarditis, may be broad for background incidence rate estimation because such cases are unlikely to be considered relevant to the vaccine safety signal under investigation ^54^. Including these codes could increase the estimated number of expected cases and consequently attenuate the O/E ratio. The EMA’s experience during the COVID-19 vaccination campaign highlighted the importance of expert review of code selection and the use of narrow and broad event definitions in sensitivity analyses to address uncertainties arising from differences in coding systems and diagnostic specificity ^54^. This example illustrates why tagging codes should be guided by the study objective and intended analytical use of the codelist. Within the VAC4EU workflow, the EDF documented in each mapping specifies the clinical definition and its intended scope, guiding codelist reviewers to classify concepts and codes as Narrow, Possible, or Exclude. Earlier work has addressed the importance of semantic harmonisation, standardised vocabulary, transparent operational definitions, and reproducible codelist development in routinely collected healthcare data ^4,13,14,26,30,55^, and the COVID-19 pandemic highlighted the need to develop valid codelists within short study timelines ^39^. In a review of 30 methodological studies, Williams et al. identified common practices including synonym-based concept identification, vocabulary hierarchy searches, clinical review, and reuse of existing code sets, while emphasising the need for software-supported workflows that facilitate the codelist lifecycle ^21^. More recent guidance such as that by Matthewman et al. has highlighted the need for transparent codelist development, versioning, documentation, and public sharing of metadata ^30^. The VAC4EU workflow incorporates these recommendations into a single environment. It combines semi-automated mapping with structured EDFs, dual clinical review, concept- and code-level tagging, quality control, version management, audit trails, and reusable study libraries. Reviewed codelists were reused across multiple projects. This reuse allows study teams to begin with an existing clinical definition rather than reconstructing a codelist for each study. It may reduce duplicated work and improve comparability between projects ^6,30,56^, while allowing concepts, codes, and tags to be adapted to specific study needs. The observed reuse of codelists across VAC4EU studies illustrates the practical value of maintaining central codelists’ libraries. When studies have comparable objectives and analytical requirements, the reuse of harmonised clinical definitions and reviewed codelists may reduce methodological variability arising from differences in code selection and support the comparability of findings across studies. The introduction of study-specific folders in CodeMapper accommodates differences in operational definitions by allowing study teams to adapt existing mappings while preserving their original definitions, code selections, and provenance.

Several existing tools and workflows support codelist development and reuse. OHDSI ATLAS supports the development of reusable concept sets within the OMOP common data model through concept selection and inclusion, exclusion, descendant, and mapping rules ^14^. OpenCodelists provides a web-based environment for developing, reviewing, maintaining, and sharing codelists within the OpenSAFELY research infrastructure ^57^. Within the DARWIN EU ecosystem, CodelistGenerator supports candidate code identification, synonym-based searches, hierarchical expansion, codelist import and export, and comparison within the OMOP vocabulary framework ^58^. These tools share several functionalities with CodeMapper, although their approaches reflect the data infrastructures within which they operate. CodeMapper uses UMLS as a common semantic layer to support codelist development across heterogeneous source coding systems, including vocabularies not represented in UMLS, without requiring prior conversion of source data to a common standard terminology. This approach is particularly relevant to distributed research networks using common data models such as ConcePTION, where semantic harmonisation is performed at the study level. Within this context, the VAC4EU workflow integrates cross-vocabulary mapping with study-specific clinical definitions, structured clinical review, and semantic classification.

### Strengths

In CodeMapper, access is restricted to authenticated users, and permissions are assigned according to user roles, which limits creation, revision, and approval of production codelists to trained users with relevant clinical or pharmacoepidemiologic expertise. Another important strength is the comprehensive version management of both mappings and vocabularies. When a new UMLS release becomes available, users can update the concept–code linkage in each mapping automatically and identify deprecated or new codes, which may reduce the effort required for codelist maintenance. Deprecated codes are retained in the codelist, allowing researchers to capture all historical records. This is particularly relevant for long-term pharmacoepidemiologic research, where studies may span several years during which coding systems evolve substantially ^20^. The workflow also supports interoperability beyond UMLS, which is very important for multinational studies, as many healthcare databases continue to use national adaptations or local coding systems. Concept-level tagging establishes a common semantic interpretation across equivalent concepts, whereas subsequent code-level review accounts for differences in hierarchy and granularity between coding systems. Dual clinical review, adjudication by experienced experts, documented definitions and decision-making, and coordinator oversight provide multiple quality-control layers that might reduce semantic drift and promote consistent application of definitions across studies ^4,10,30^. Together with machine-readable exports, this governance framework aligns closely with current recommendations for reusable and interoperable codelist development ^3,30^. This workflow is also aligned with FAIR principles. Metadata and search functions support findability, credential-controlled access supports accessibility, cross-vocabulary mappings and structured export functions support interoperability, and finally versioned codelists, transparent definitions, and a central repository support reuse ^29^.

### Limitations

Several limitations should be considered. Semantic harmonisation cannot eliminate heterogeneity in clinical recording practices between healthcare systems and databases ^9^. The same clinical concept may still be represented differently in heterogeneous health care settings because of local coding behaviour or reimbursement incentives; therefore, validation studies and sensitivity analysis may be required ^3,4,8,14,30,59^. Although CodeMapper supports integration of non-UMLS vocabularies, establishing and maintaining these mappings still depends on expert review. Even with harmonised clinical definitions and codelists, differences in data provenance, data flow, and completeness across healthcare databases may affect case identification and the comparability of study findings. Although the workflow was implemented across multiple studies and coding systems, its efficiency and mapping accuracy were not formally compared with alternative approaches or the previous CodeMapper workflow. Consequently, potential improvements in development time, workload, and error reduction remain to be quantified.

### Data and Software Availability

All mappings are maintained in the VAC4EU CodeMapper environment under consortium governance. Exported codelists include full metadata on vocabulary versions, tags, lineage, and mapping identifiers. Access is granted to authorised partners in accordance with VAC4EU data governance policies.

### Future directions

Future developments should focus on improving workflow efficiency through the integration of artificial intelligence into codelist development and review ^24,60^.

## CONCLUSION

CodeMapper provides a secure web application for semantic harmonisation in multinational pharmacoepidemiologic studies. The VAC4EU semantic harmonisation workflow facilitates multidisciplinary collaboration among clinicians, epidemiologists, ontologists, and data engineers, combining clinical knowledge with technical expertise throughout codelist development and review. This collaborative approach supports the clinical accuracy of codelists and phenotype definitions, and the long-term sustainability of the semantic harmonisation process. Although developed for vaccine safety studies, the underlying governance framework has now been applied to other real-world evidence studies using distributed healthcare data.

## Data Availability

All data produced in the present study are available upon reasonable request to the authors

## AUTHOR CONTRIBUTION

SM, JRA, CED, CR, JF, AA, VE, AG, GH, GR, VH, CLAN, LG, AVM, TA, DEM, SaM, and MD contributed to codelist development and review (data curation), providing clinical, epidemiological, and local data-source expertise to support semantic harmonisation of codelists across participating databases. BB contributed to the conceptualisation and software development of CodeMapper. SM, JRA, and VH contributed to the conceptualisation and refinement of the semantic harmonisation workflow. VH and CLAN contributed to data quality control. SM performed the analysis of workflow implementation and codelist reuse and prepared the original manuscript draft. DW was responsible for project management. MCJMS provided overall project supervision. All authors reviewed the manuscript and provided critical feedback.

## ACKNOWLEDGEMENTS

The authors would like to thank all data source experts and data access providers who contributed to the semantic harmonisation activities within the VAC4EU network. In particular, we acknowledge the valuable contributions of the Institut Universitari d’Investigació en Atenció Primària Jordi Gol (IDIAPJGol), the Base de Datos para la Investigación Farmacoepidemiológica en Atención Primaria (BIFAP), the Pedianet database, the Norwegian healthcare registries, the Danish national health registries, the Drug Safety Research Unit (DSRU), and the Agenzia Regionale di Sanità della Toscana (ARS Toscana). Their expertise in local coding systems, data structures, and clinical practices supported the development, review, and implementation of harmonised codelists across participating European healthcare databases. The authors gratefully acknowledge Miranda Davies, Sandeep Dhanda, and Kathryn Morton for their substantial contributions to the incorporation of MEDCODEIDs and the comprehensive revision of the codelists.

---

**Supplementary Table 1.** Glossary table for the clinical-system prefixes which indicates the organ or system to which the variable belongs to.

| **Abbreviation** | **Meaning** |
|---|---|
| **B** | Blood and hematopoietic organs |
| **C** | Cardiac diseases |
| **D** | Digestive tract diseases |
| **E** | Endocrine, metabolic, or nutritional diseases |
| **G** | Genitourinary diseases |
| **H** | Healthcare setting and sources |
| **I** | Infectious disease |
| **Im** | Immunity diseases |
| **L** | Lifestyle and demographics |
| **M** | Musculoskeletal, joints, and connective tissue diseases |
| **Ment** | Mental or behavioral diseases |
| **N** | Neurological and nervous system diseases |
| **O** | Others |
| **P** | Pregnancy, puerperium, and perinatal diseases |
| **R** | Respiratory diseases |
| **Sk** | Skin diseases |
| **SO** | Sensory organ disorders |
| **TP** | Tests and procedures |
| **V** | Vascular and circulatory system diseases |

**Supplementary Table 2.** Coding systems use across 34 projects.

| **Diagnostic coding system** | **Procedure coding system** | **Medication coding system** |
|---|---|---|
| MEDCODEID | ICD9PCS | ATC |
| SNOMEDCT_US | ICD10PCS | PRODCODEID |
| ICD10CM | CCAM |  |
| ICD10DA | CVP |  |
| ICD9CM | PROCDA |  |
| SCTSPA | NCMP-NCSP-NCRP |  |
| ICD10_2019 | ZA |  |
| ICPC2P | HCPCS |  |
| ICD10 | CBV |  |
| ICPC | HCPT |  |
| RCD | NCSP |  |
| RCD2 | GHM |  |
| MTHICD9 | ITA_procedures_coding_system |  |
| ICPC2EENG | HSD_ACCERT |  |
| ICD9CMP | IR_NAT_V |  |
| SNM | CVV |  |
| ICPC2EDUT | OPCS |  |
| ICPC2 |  |  |
| ICDO3 |  |  |
| ICD10BPA |  |  |
| MDR |  |  |
| ICD10ES |  |  |

**Supplementary Figure 1.**
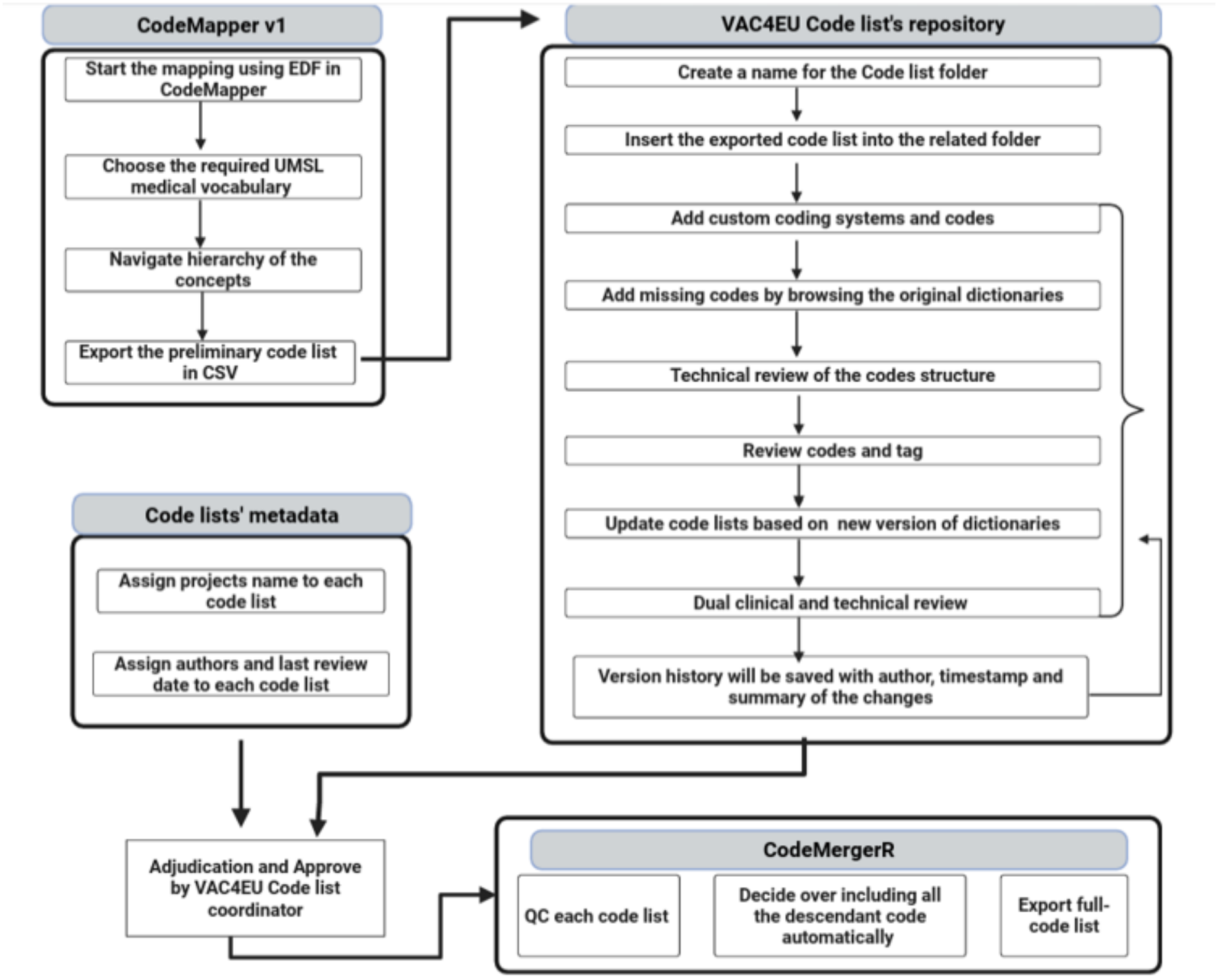
PreviousVAC4EU semantic harmonisation workflow Overview of the previous workflow, which relied on four separate environments. CodeMapper was used to construct each codelist; SharePoint was used to store, review, and manage codelists; a central “Mother Excel” file-maintained metadata for each codelist and its associated projects; and CodeMergerR, a Shiny application, was used to merge codelists, perform technical quality checks, and generate the final consolidated codelist for downstream analytical pipelines. EDF, Event Definition Form; QC, Quality check, UMLS, Unified Medical Language System

## General terminology in semantic harmonisation and phenotyping

| **Term** | **Definition** |
|---|---|
| Code | An identifier, typically represented by a numeric or alphanumeric string, associated with a specific meaning within a coding system. [1] |
| Codelist | A defined collection of codes from one or more coding systems selected to represent a clinical condition, event, intervention, or other study variable in routinely collected healthcare data. [2] |
| Coding system | An organised set of codes and associated terms used to represent clinical or biomedical information. Examples include ICD-9-CM, ICD-10, SNOMED CT, ICPC, and Read codes. [1] |
| Computable phenotype | An operational representation of a health-related characteristic or condition that can be identified from electronic healthcare data using specified data elements and computational rules. [3,4] |
| Concept | A distinct clinical or biomedical meaning that may be expressed through different terms and represented by codes across different coding systems. [5] |
| Concept Unique Identifier (CUI) | A unique identifier assigned by the UMLS Metathesaurus to a concept, linking terms and codes from different source vocabularies that represent the same meaning. [5] |
| Descendant | A concept or code located below another concept or code within a terminology hierarchy, generally representing a more specific meaning. [6] |
| Descendant expansion | The process of extending a selection of concepts or codes to include their descendants within a terminology hierarchy. [7] |
| Narrower concept | A concept representing a more specific clinical or biomedical meaning relative to another concept within a terminology hierarchy. [7] |
| Broader concept | A concept representing a more general clinical or biomedical meaning within a terminology hierarchy, under which more specific concepts may be organised. [7] |
| Phenotype | A health-related characteristic, condition, measurement, or healthcare event that can be observed or derived from patient data. [4] |
| Phenotype algorithm | A set of computational rules specifying how healthcare data elements, including clinical codes and temporal criteria where applicable, are combined to identify a phenotype. [8] |

*1. Health Level Seven International. Using codes in resources. FHIR Release 4, Version 4.0.1. Accessed November 30, 2026. https://hl7.org/fhir/R4/terminologies.html*
*2. Springate DA, Kontopantelis E, Ashcroft DM, et al. ClinicalCodes: an online clinical codes repository to improve the validity and reproducibility of research using electronic medical records. PLoS One. 2014;9(6):e99825. doi:10.1371/journal.pone.0099825*
*3. US Food and Drug Administration. Real-World Data: Assessing Electronic Health Records and Medical Claims Data to Support Regulatory Decision-Making for Drug and Biological Products: Guidance for Industry. Published July 2024. Accessed November 30, 2026. https://www.fda.gov/media/152503/download*
*4. Health Data Research UK. HDR UK CALIBER Phenotype Library. Accessed November 30, 2026. https://phenotypes.healthdatagateway.org/*
*5. National Library of Medicine. Metathesaurus. In: UMLS Reference Manual. National Library of Medicine; 2009. Updated August 20, 2021. https://www.ncbi.nlm.nih.gov/books/NBK9684/*
*6. SNOMED International. Descendant. SNOMED CT Glossary. Accessed November 30, 2026. https://docs.snomed.org/snomed-international-documents/snomed-ct-glossary/d/descendant*
*7. SNOMED International. SNOMED CT logical model. SNOMED CT Starter Guide. Accessed November 30, 2026. https://docs.snomed.org/snomed-ct-practical-guides/snomed-ct-starter-guide/5-snomed-ct-logical-model*
*8. Shivade C, Raghavan P, Fosler-Lussier E, et al. A review of approaches to identifying patient phenotype cohorts using electronic health records. J Am Med Inform Assoc. 2014;21(2):221-230. doi:10.1136/amiajnl-2013-001935*

## Specific terminology used in CodeMapper environment

| **Term** | **Definition** |
|---|---|
| Code tab | The interface within a mapping where individual codes associated with selected concepts and coding systems are reviewed and classified. Custom codes can also be entered and linked to concepts. |
| Concept tab | The interface within a mapping where candidate clinical concepts, their UMLS identifiers, and available hierarchical relationships are displayed and reviewed against the study definition. |
| Custom code | A code from a non-UMLS coding system that is manually entered into CodeMapper and linked to a relevant concept. It is identified as custom to distinguish its provenance from UMLS-derived mappings. |
| Custom vocabulary | A coding system not represented in UMLS that is incorporated into CodeMapper to support codelist development for participating data sources. |
| Mapping | A structured representation in CodeMapper of a study-defined clinical meaning and its associated concepts and codes across one or more coding systems. |
| Remap | A CodeMapper function that updates concept–code associations using a newer UMLS version. Resulting changes are subject to review before adoption of the updated mapping. |
| Event Definition Form (EDF) | A structured document specifying the clinical definition, analytical role, and relevant operational criteria of a study variable to guide codelist and phenotype development. |
| Main VAC4EU Codelist Library | The central collection of VAC4EU mappings that have completed the required clinical review and quality-control procedures and have been approved for reuse. |
| Narrow | A classification assigned to a concept or code considered appropriate for inclusion according to the study-specific definition and intended analytical use. |
| Possible | A classification assigned to a concept or code that may capture the condition or event of interest but is insufficiently specific for classification as Narrow under the study definition. |
| Exclude | A classification assigned to a concept or code that does not meet the study-specific definition. The classification is retained to document the review decision. |

## Roles and responsibilities

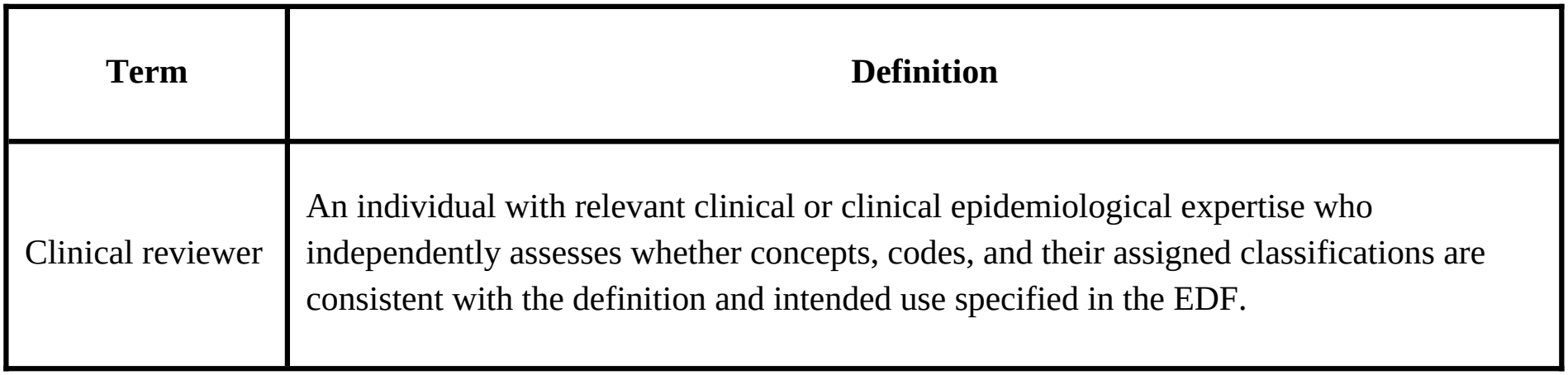
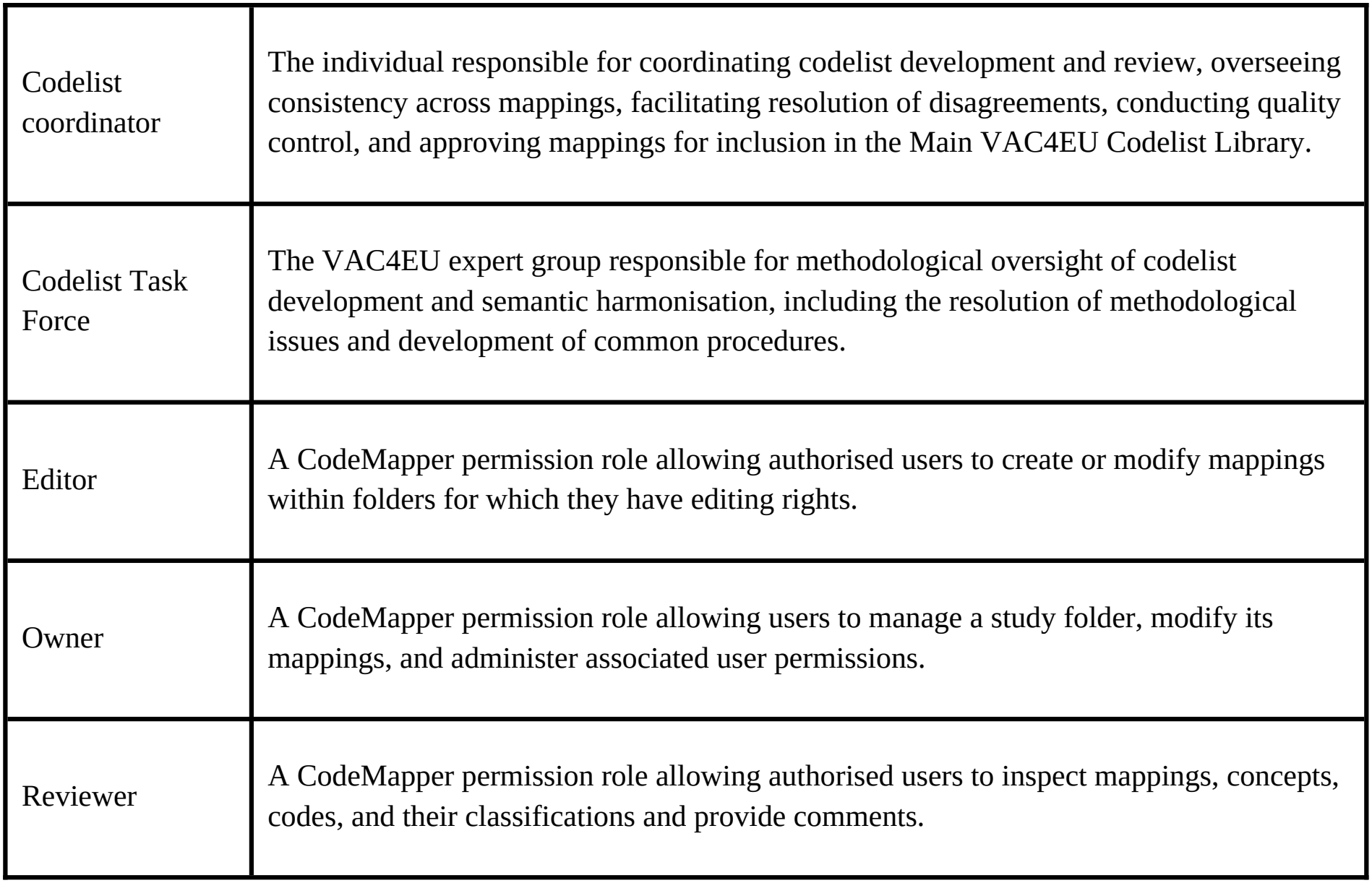

## Annex 2. Bell’s palsy codelist

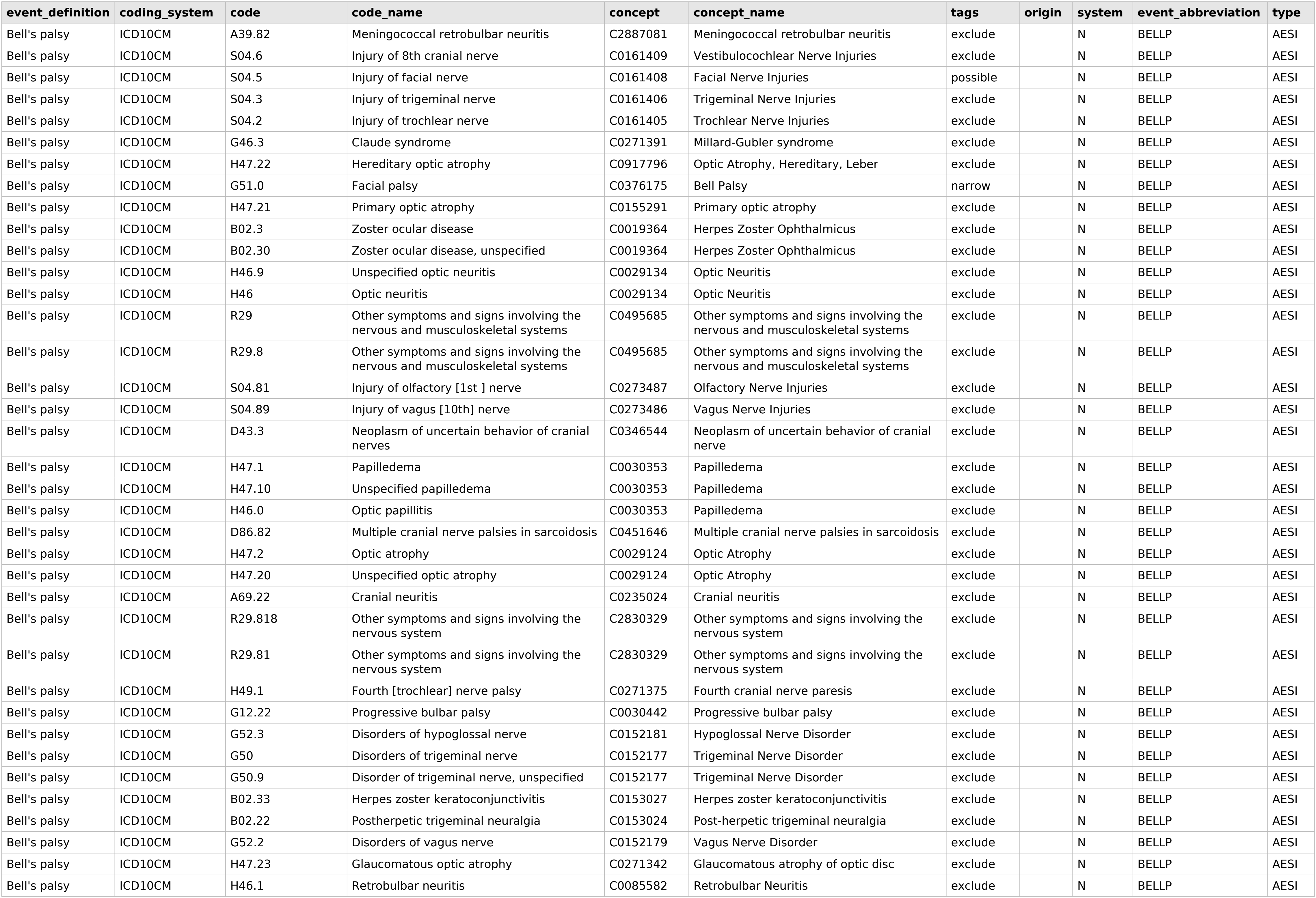
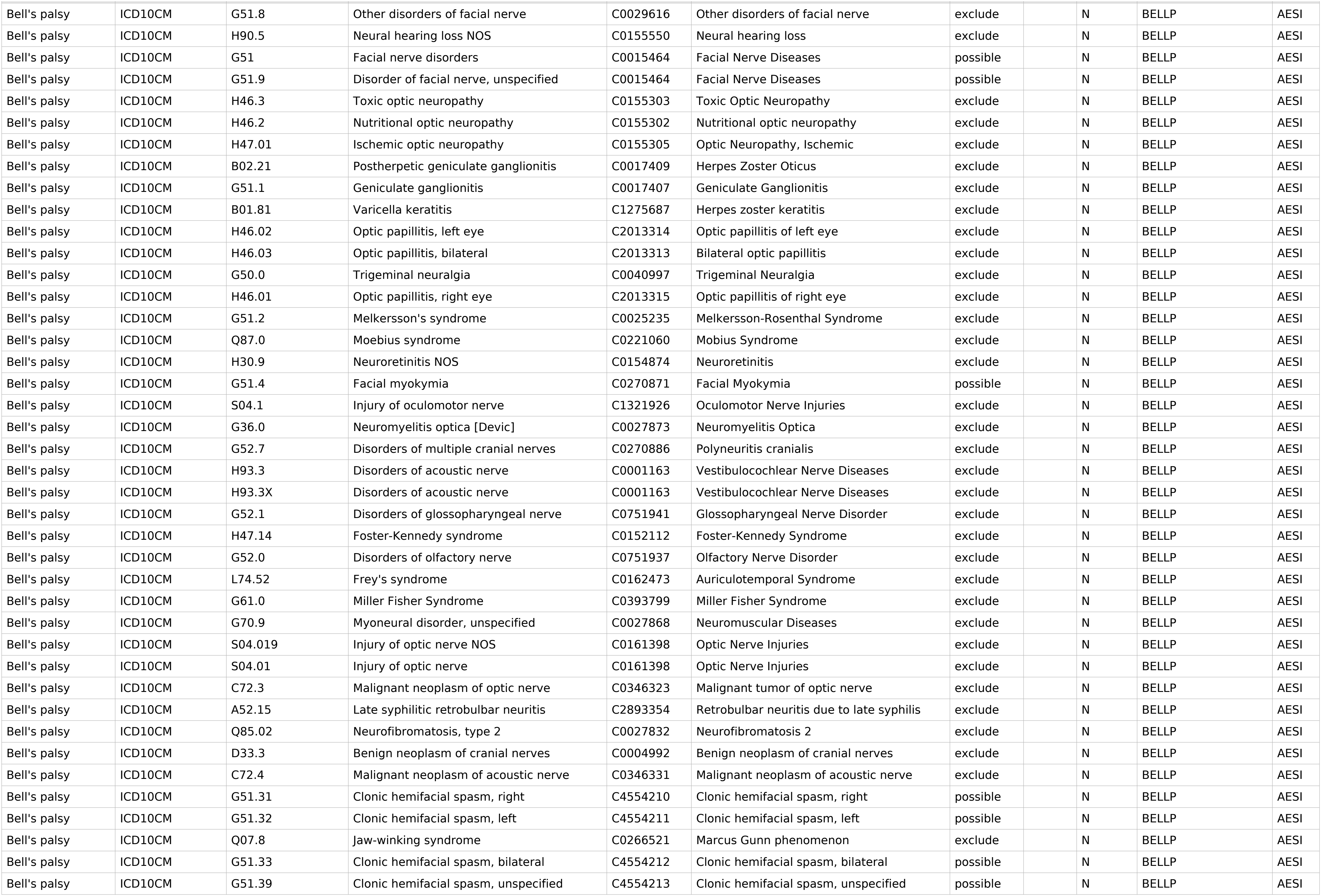
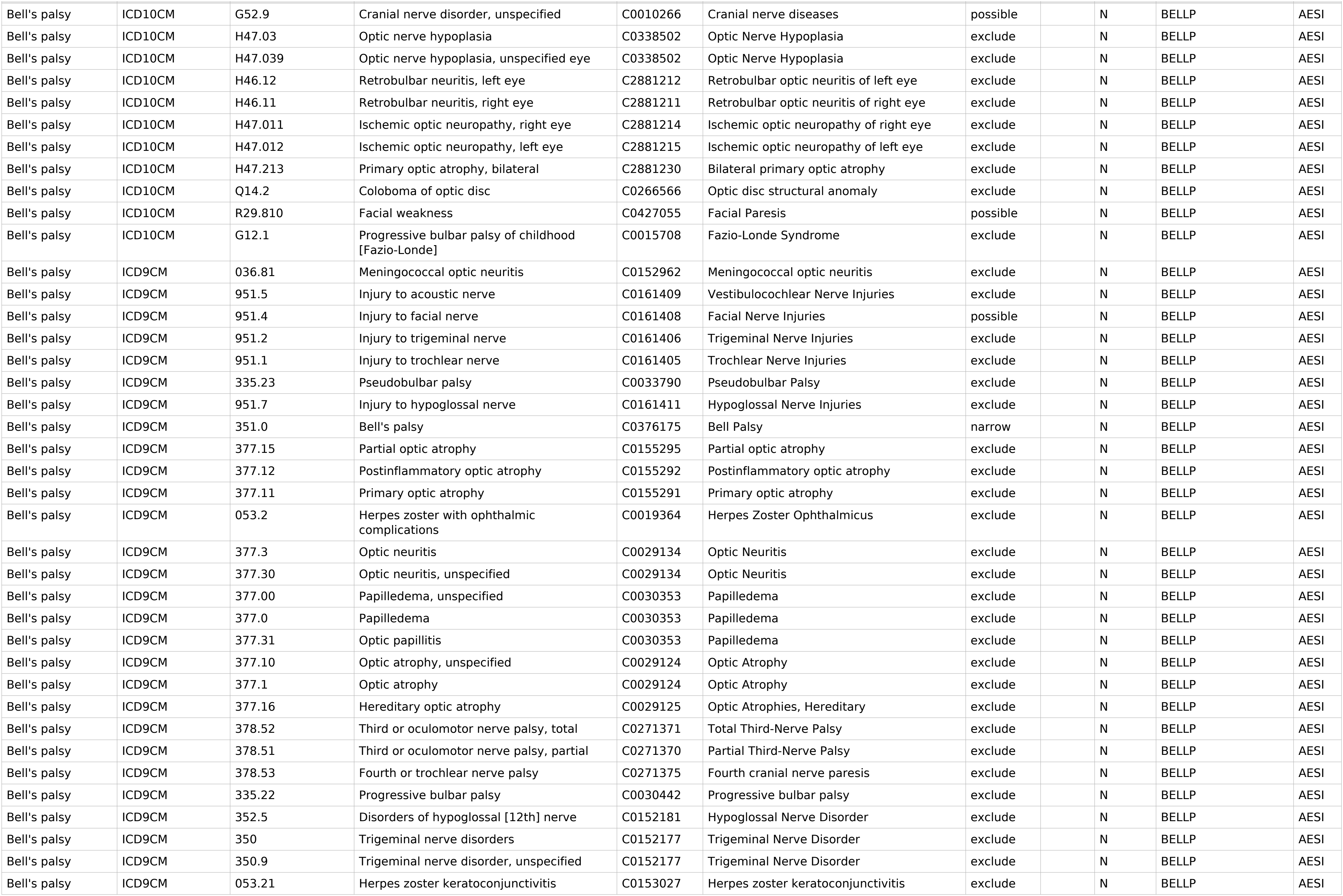
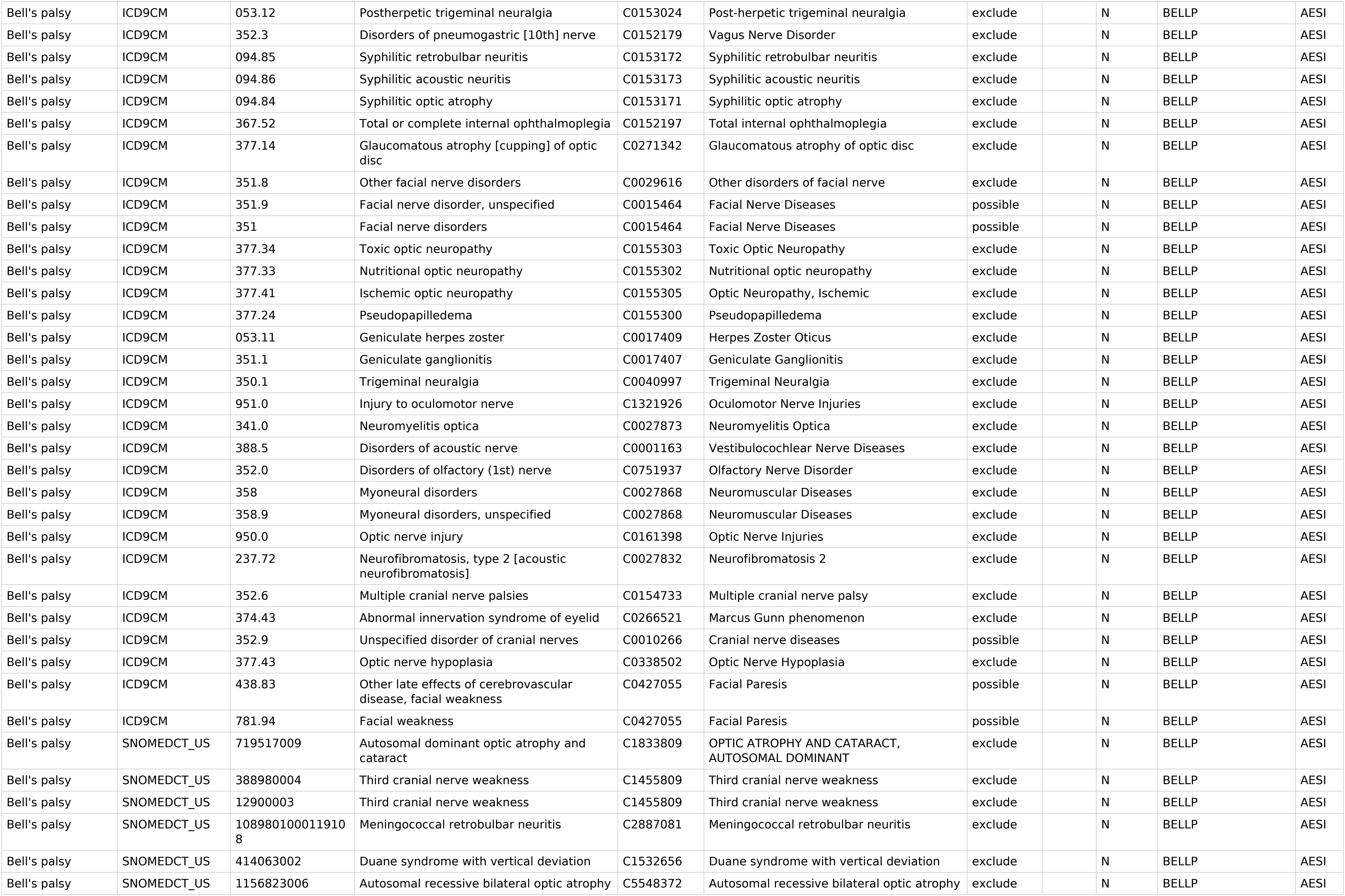
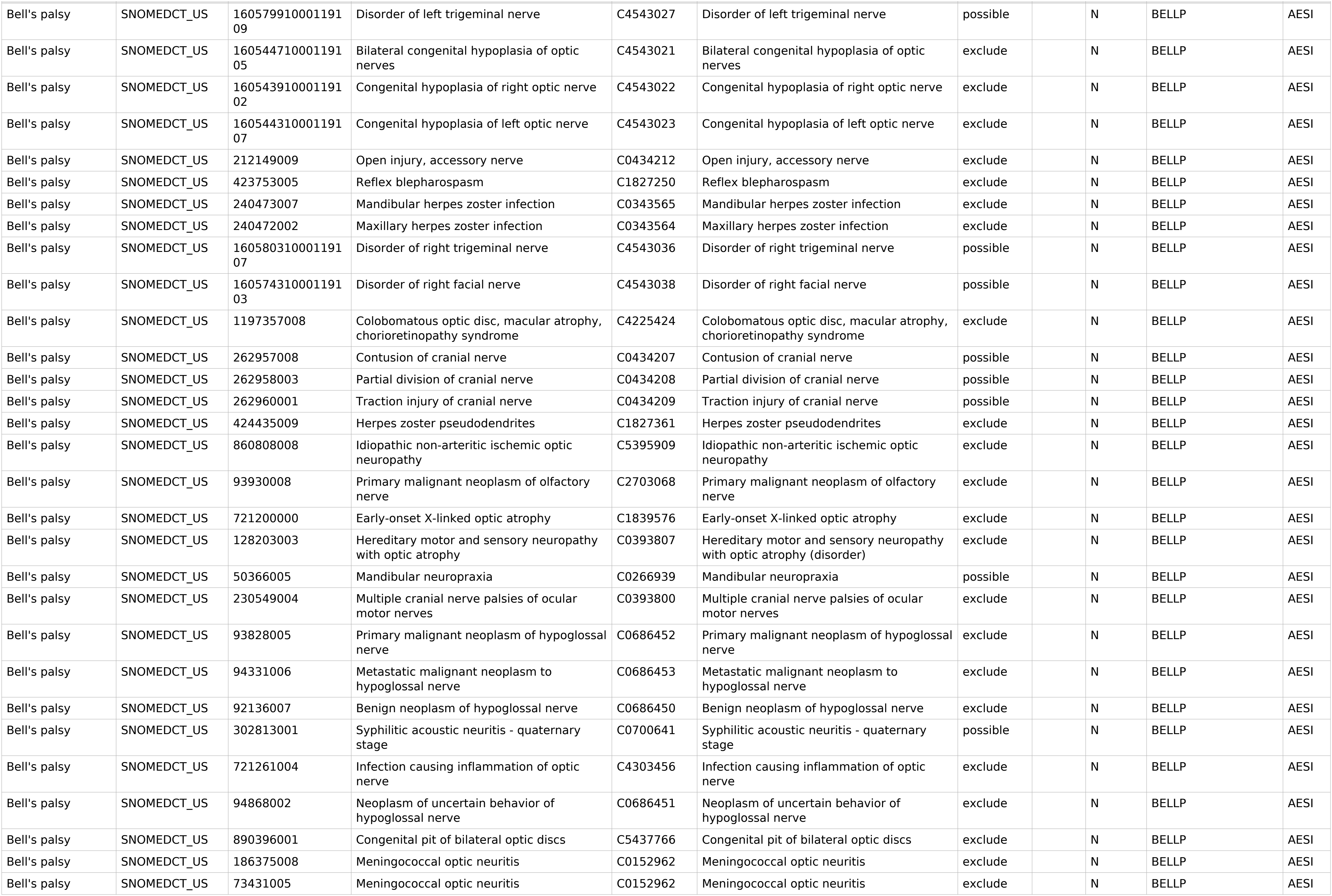
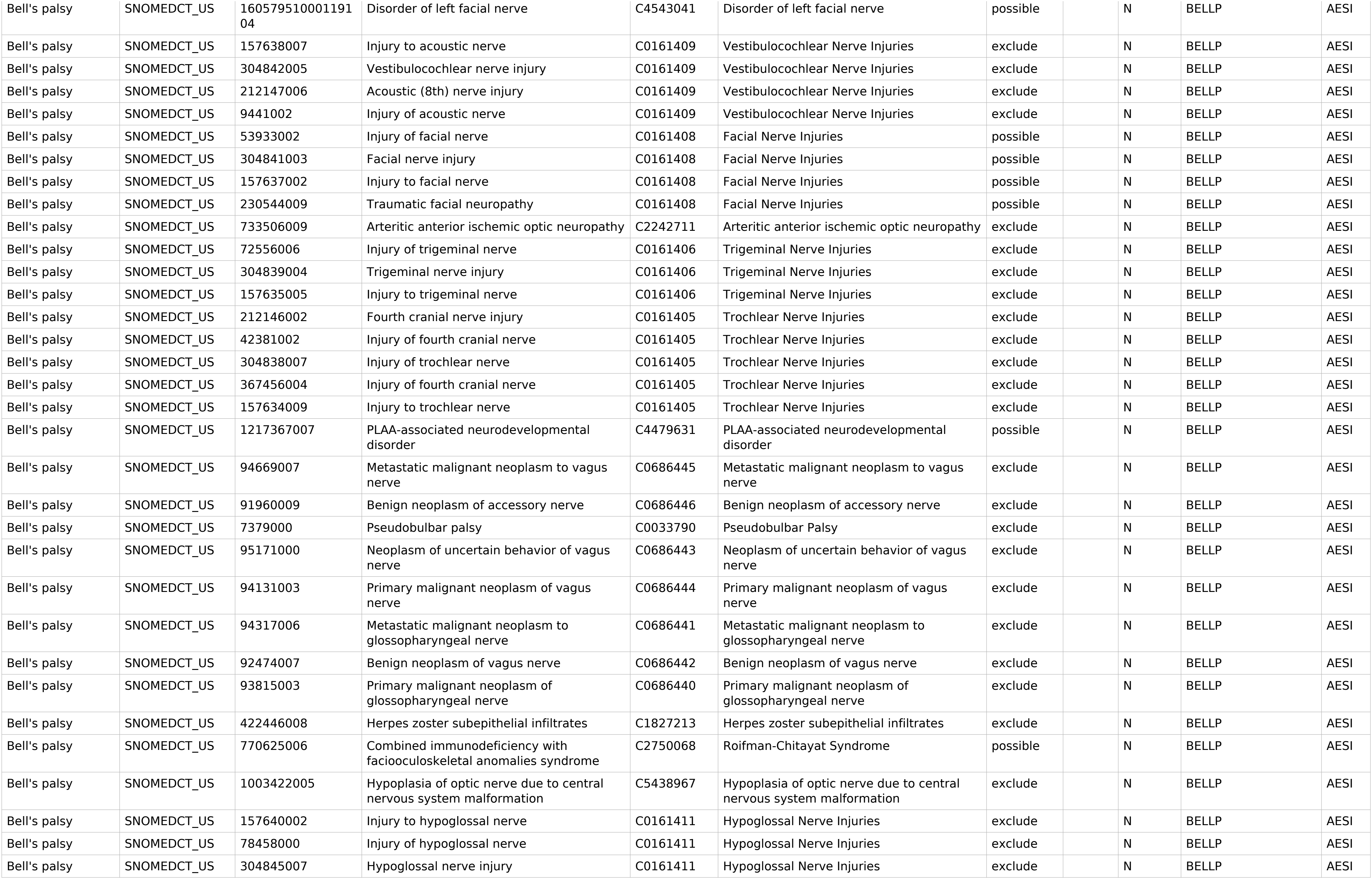
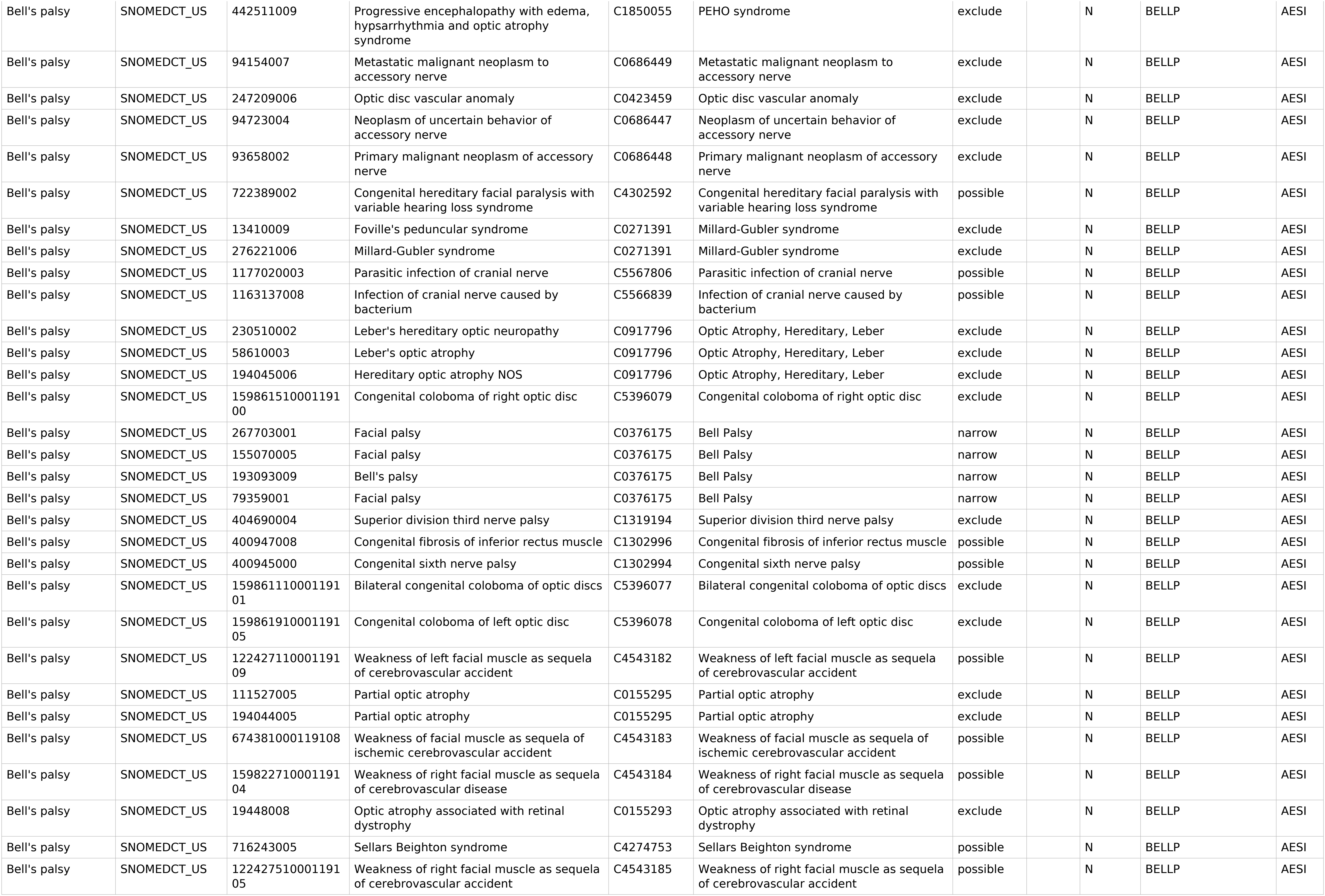
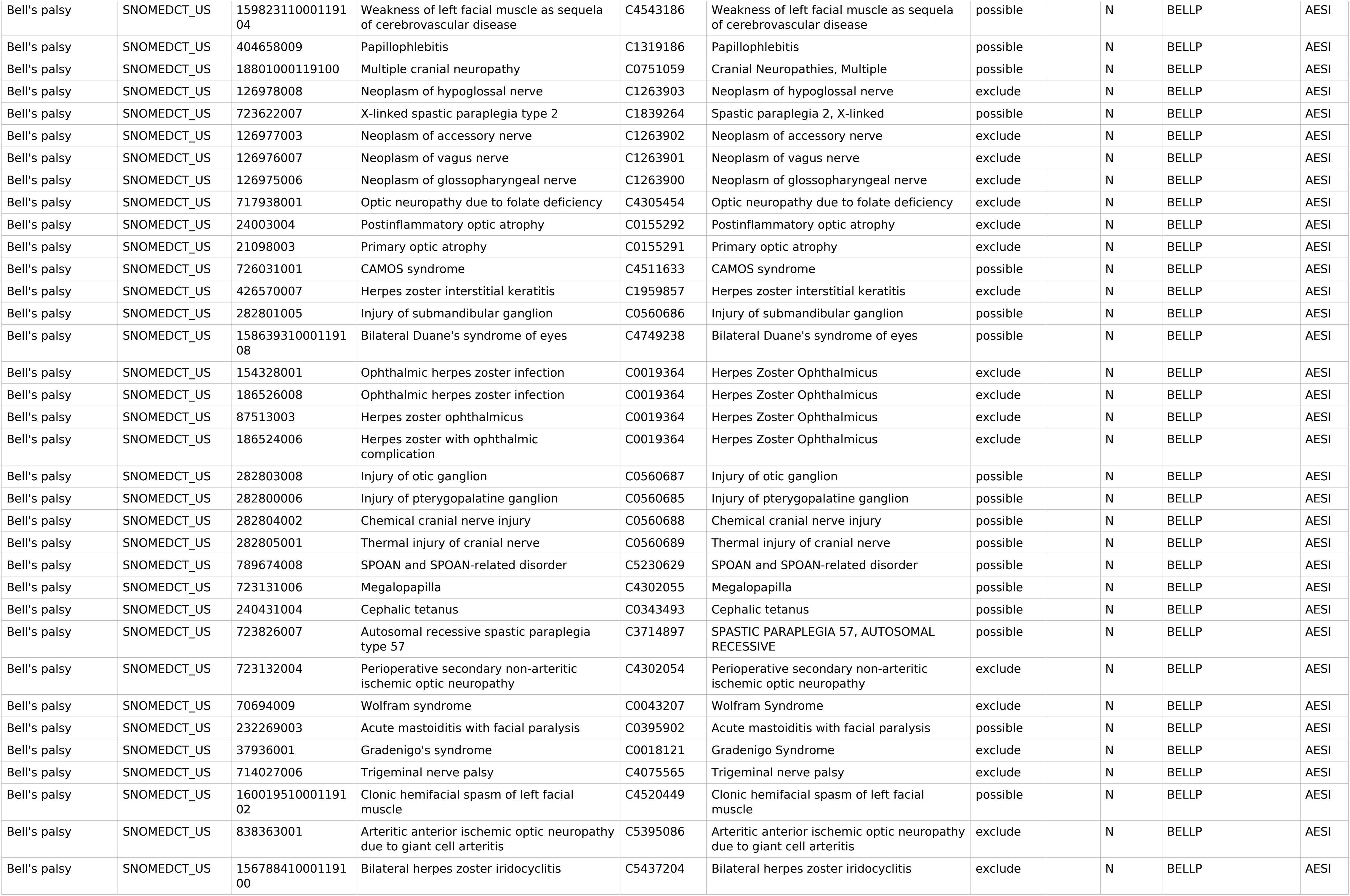
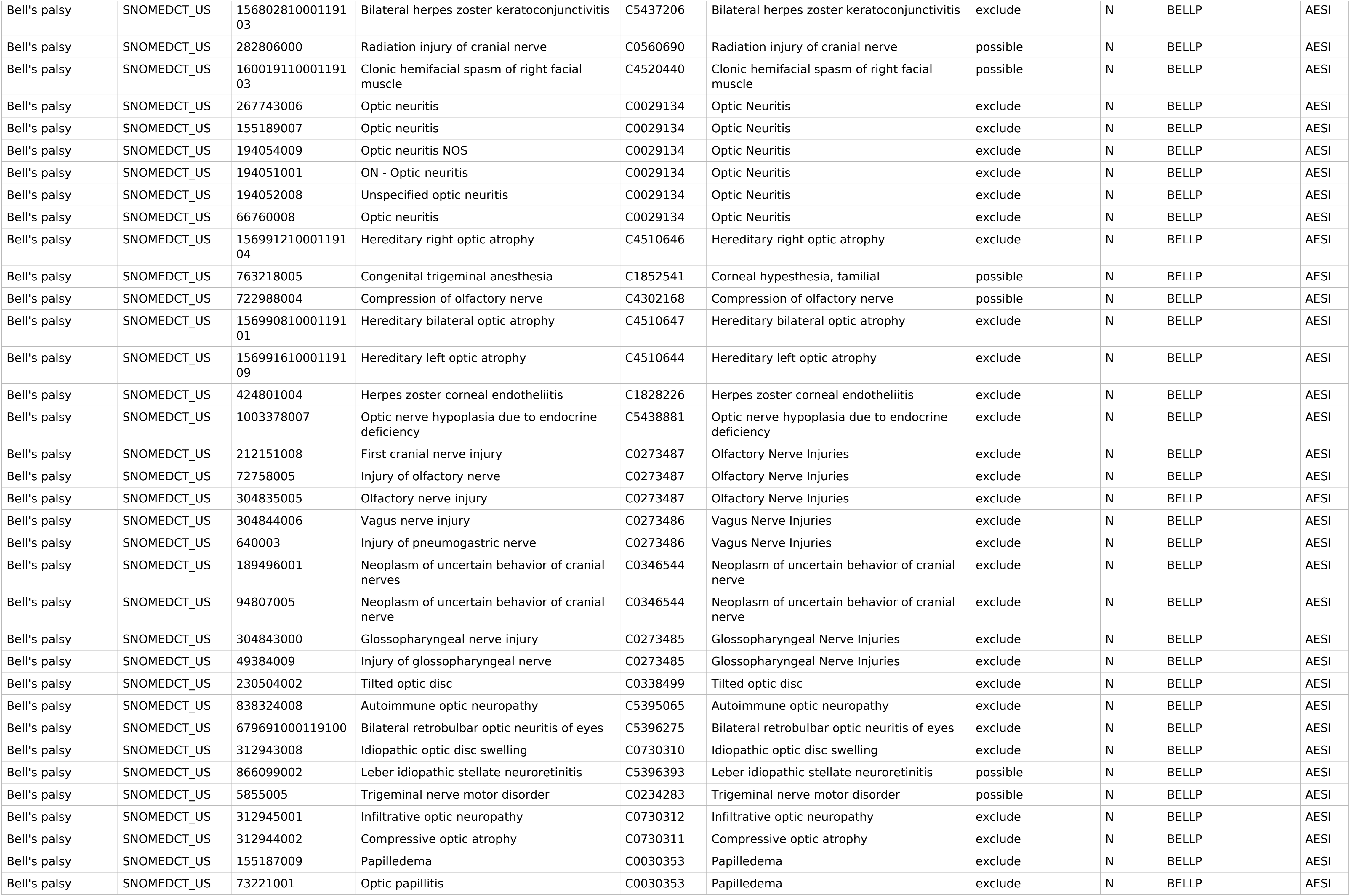
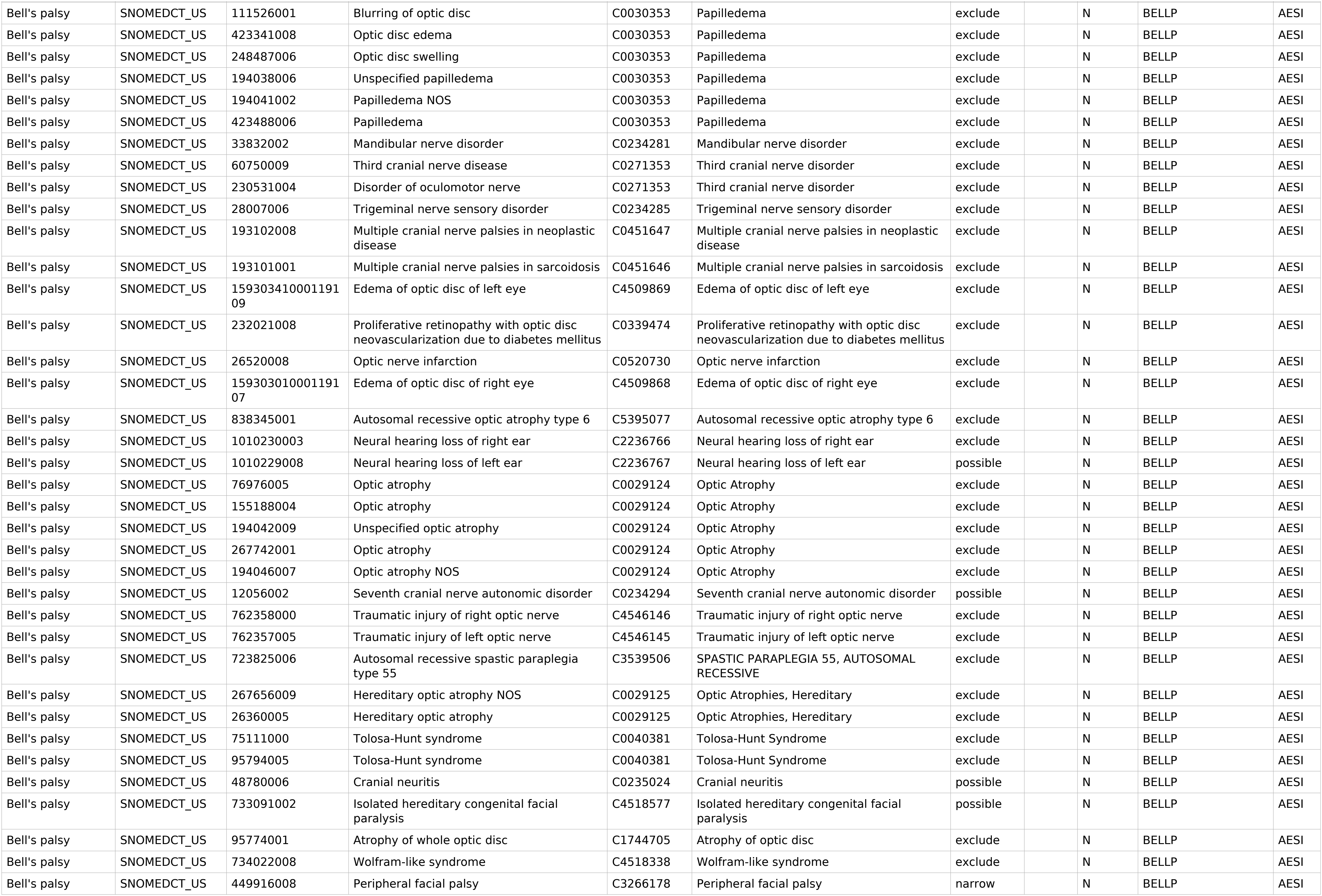
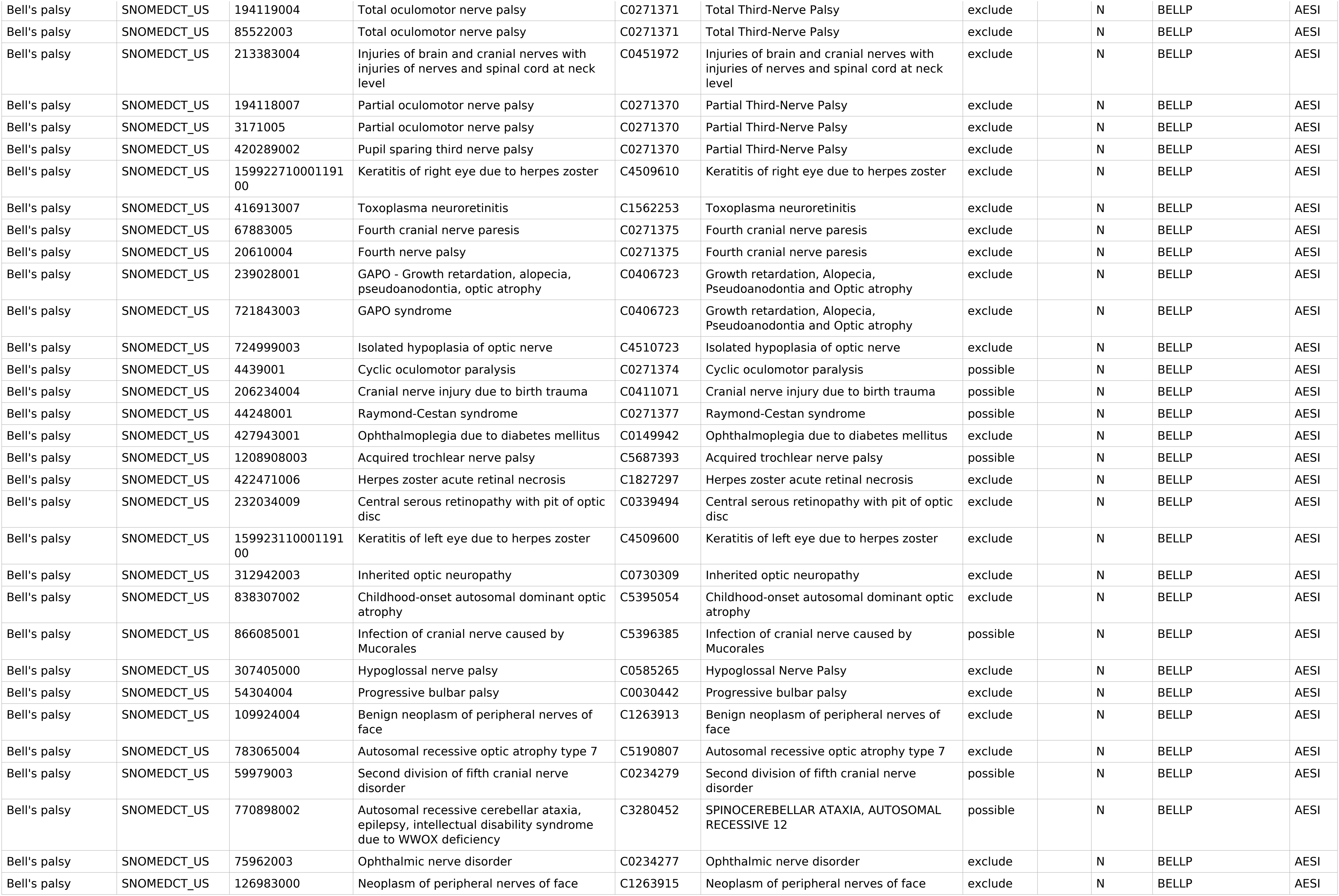
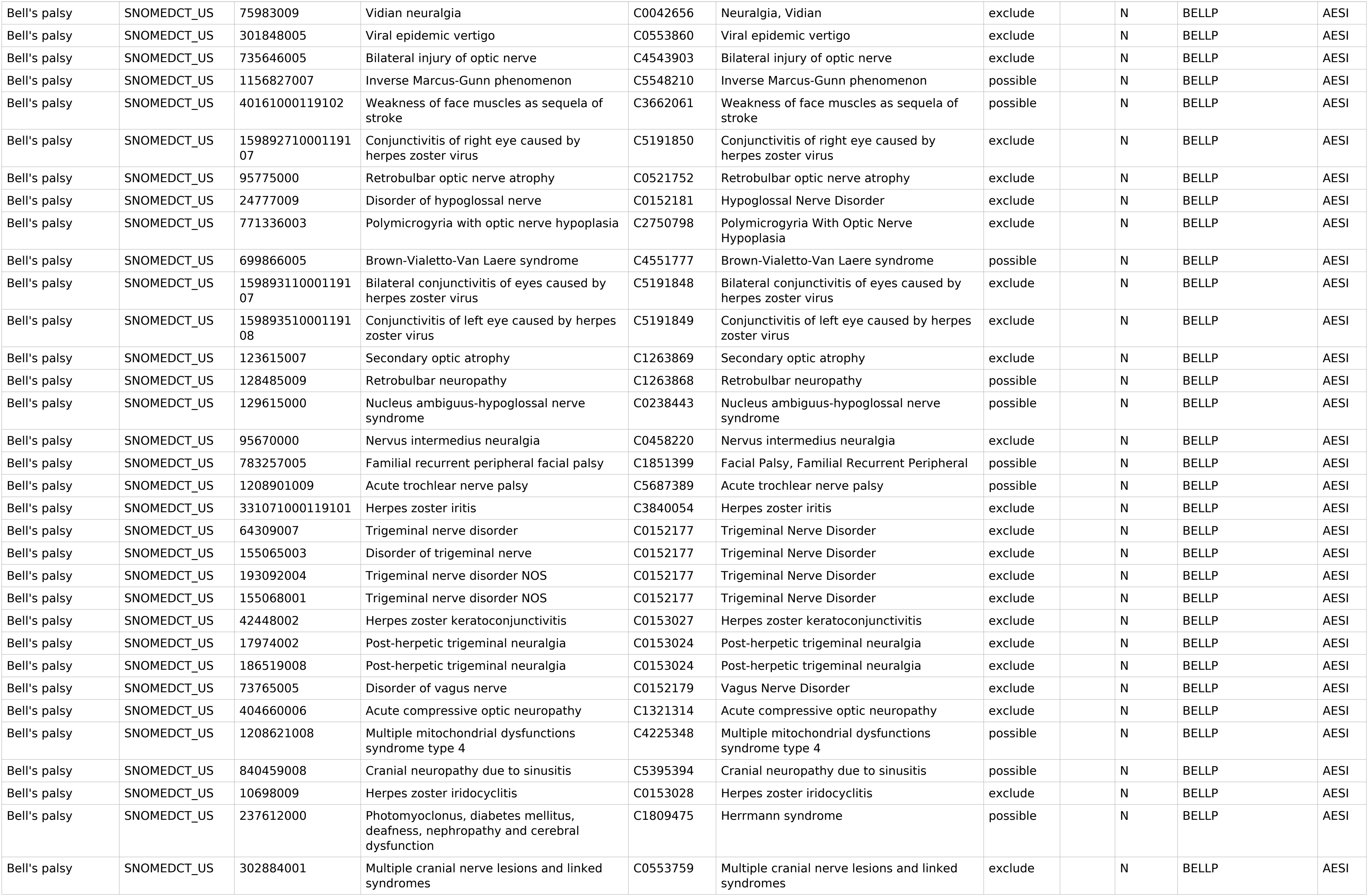
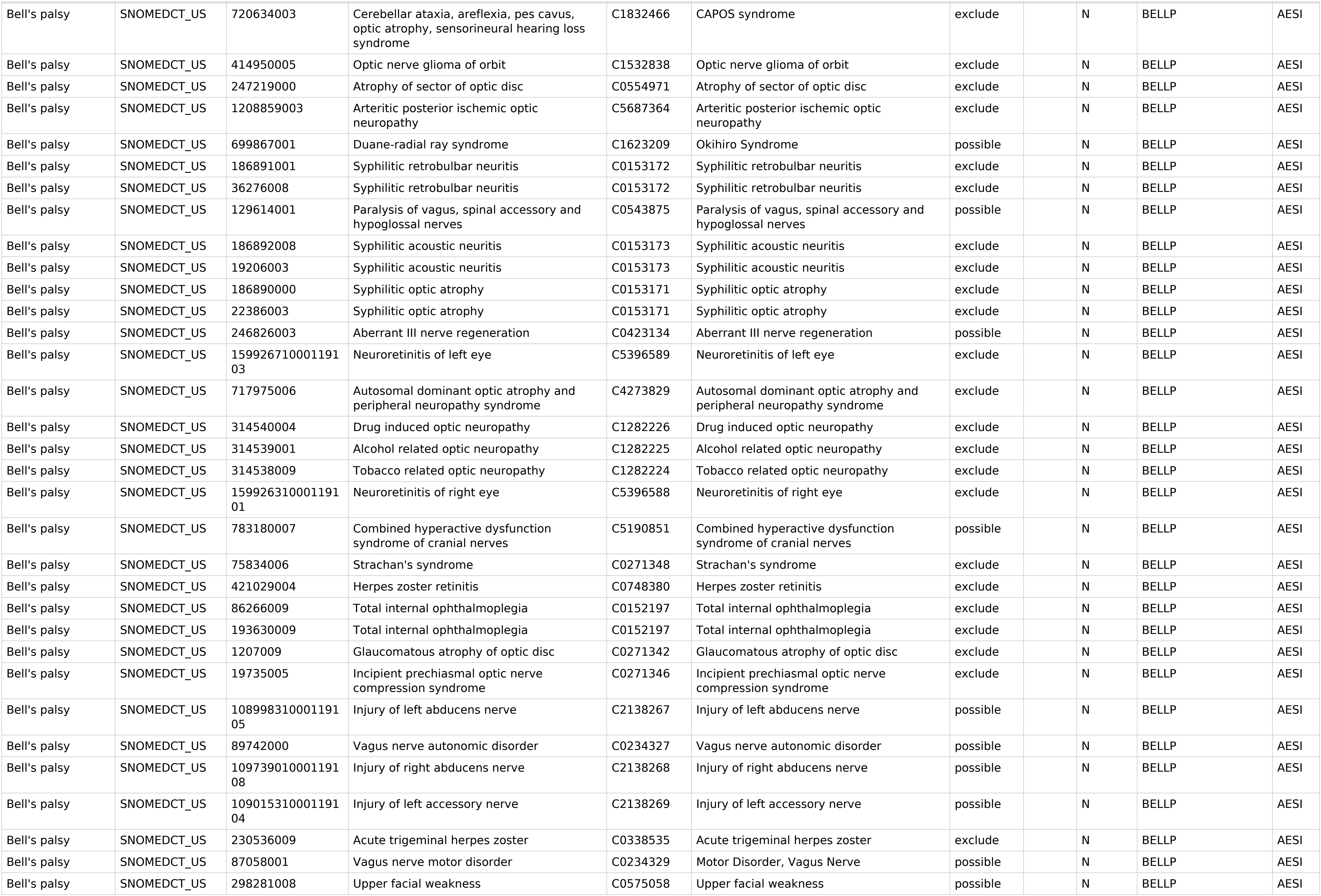
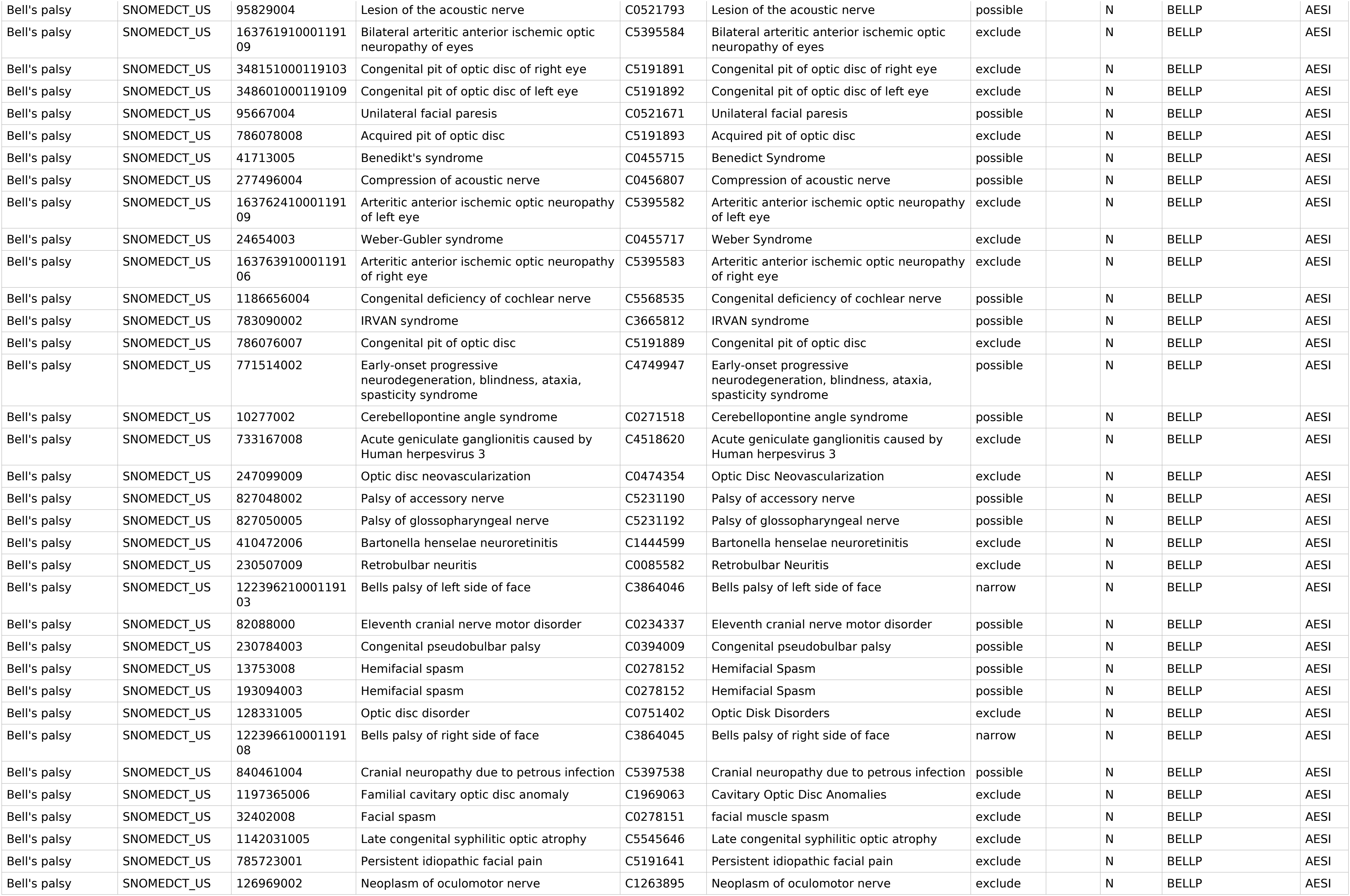
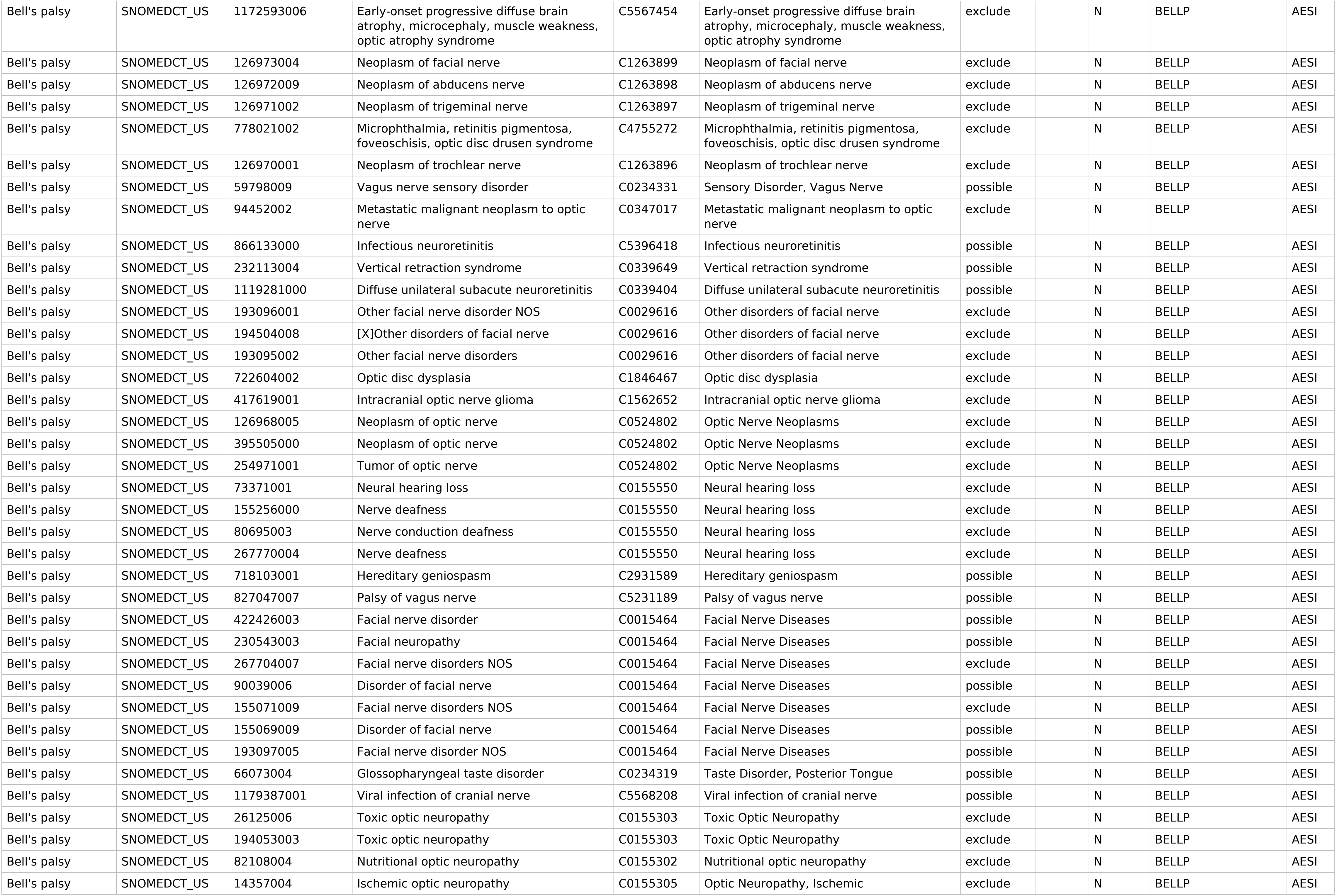
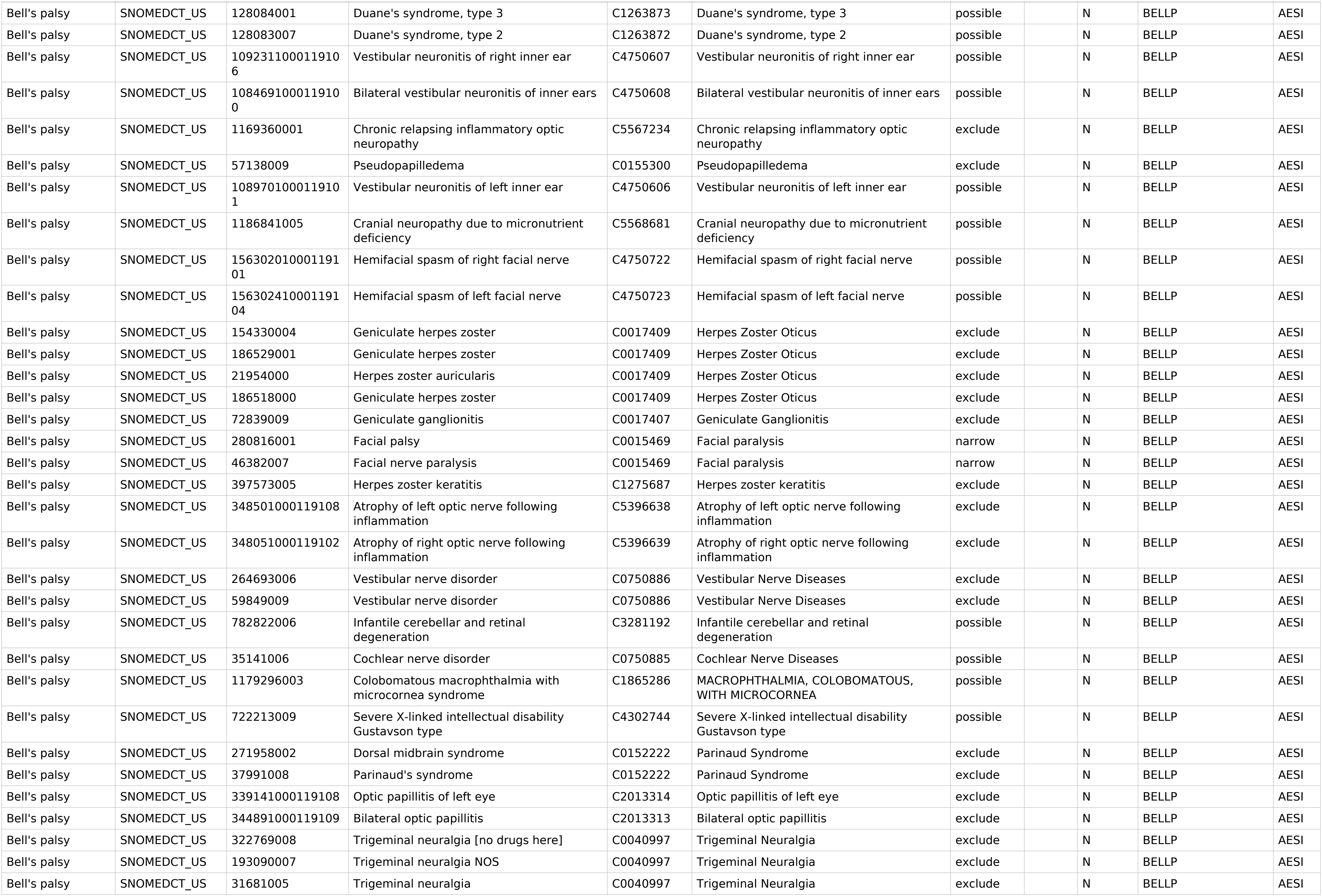
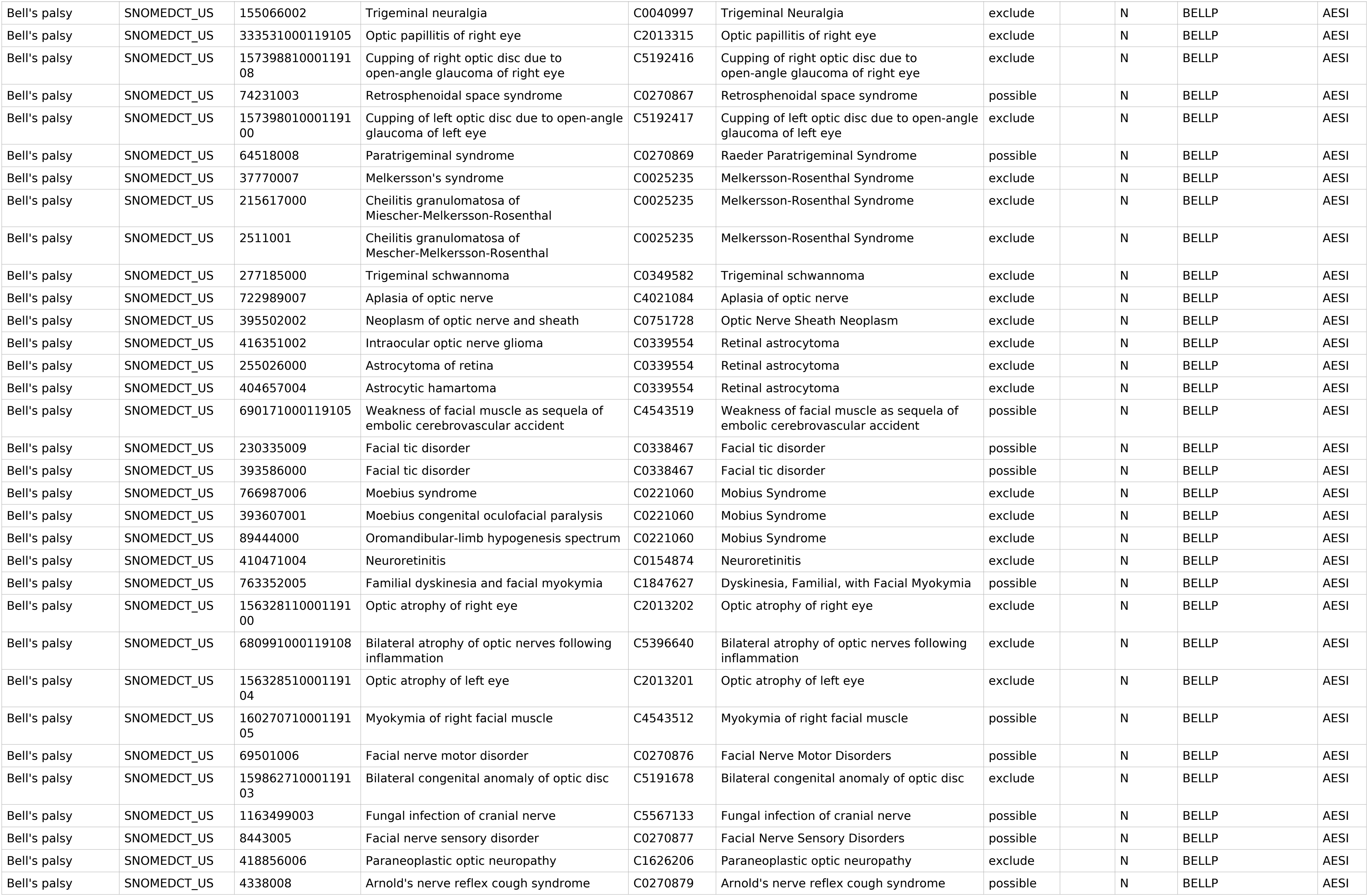
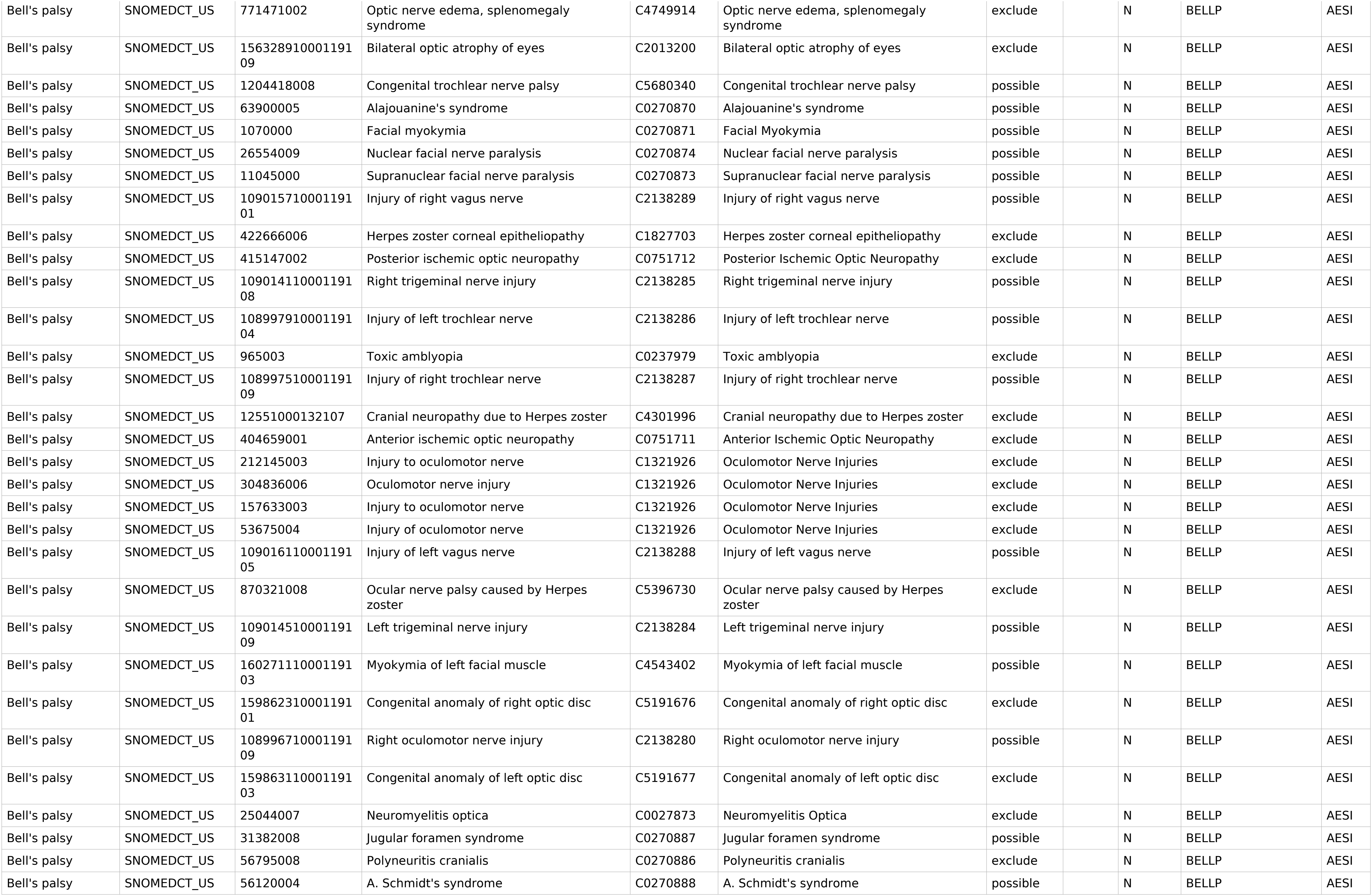
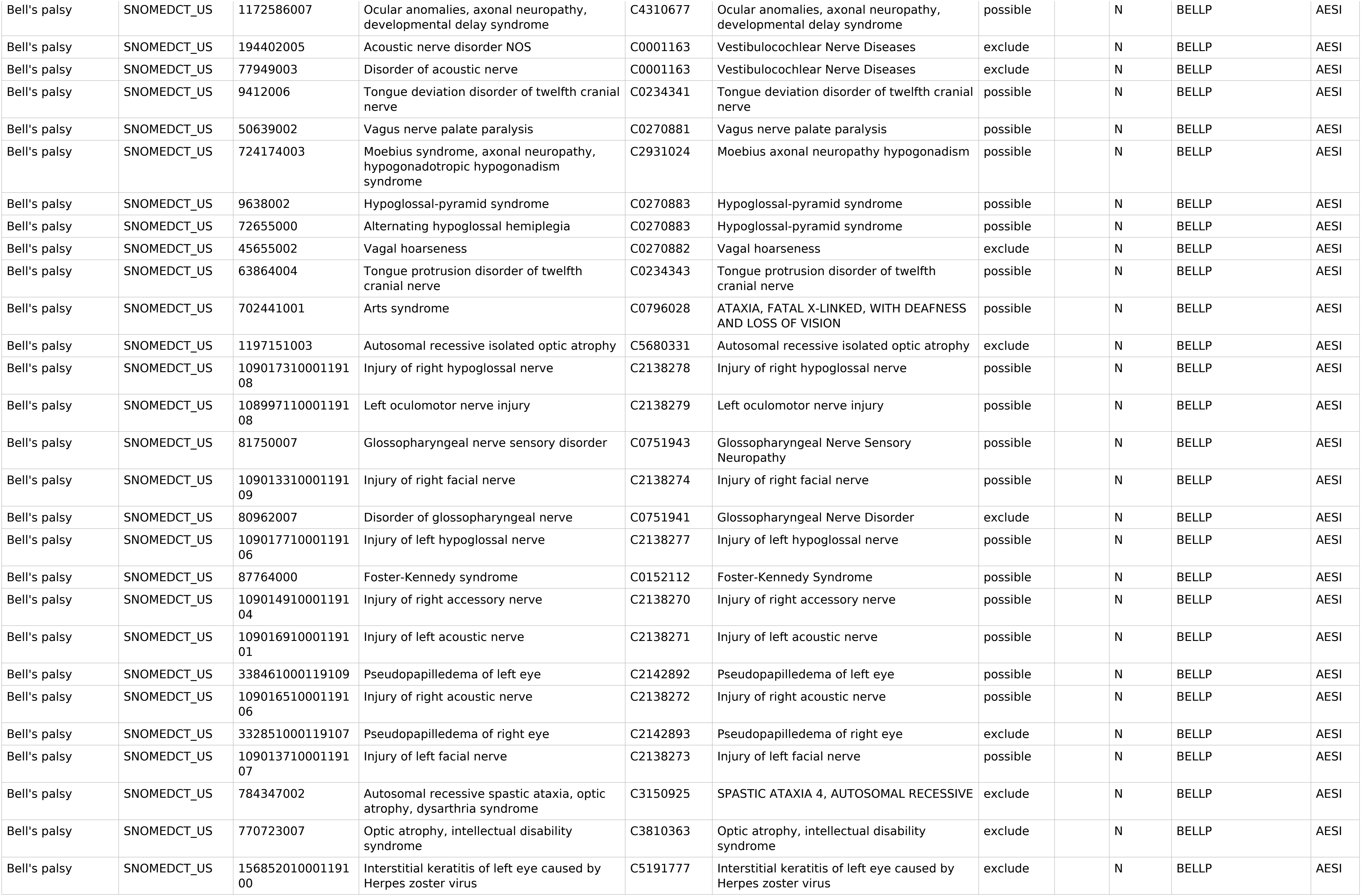
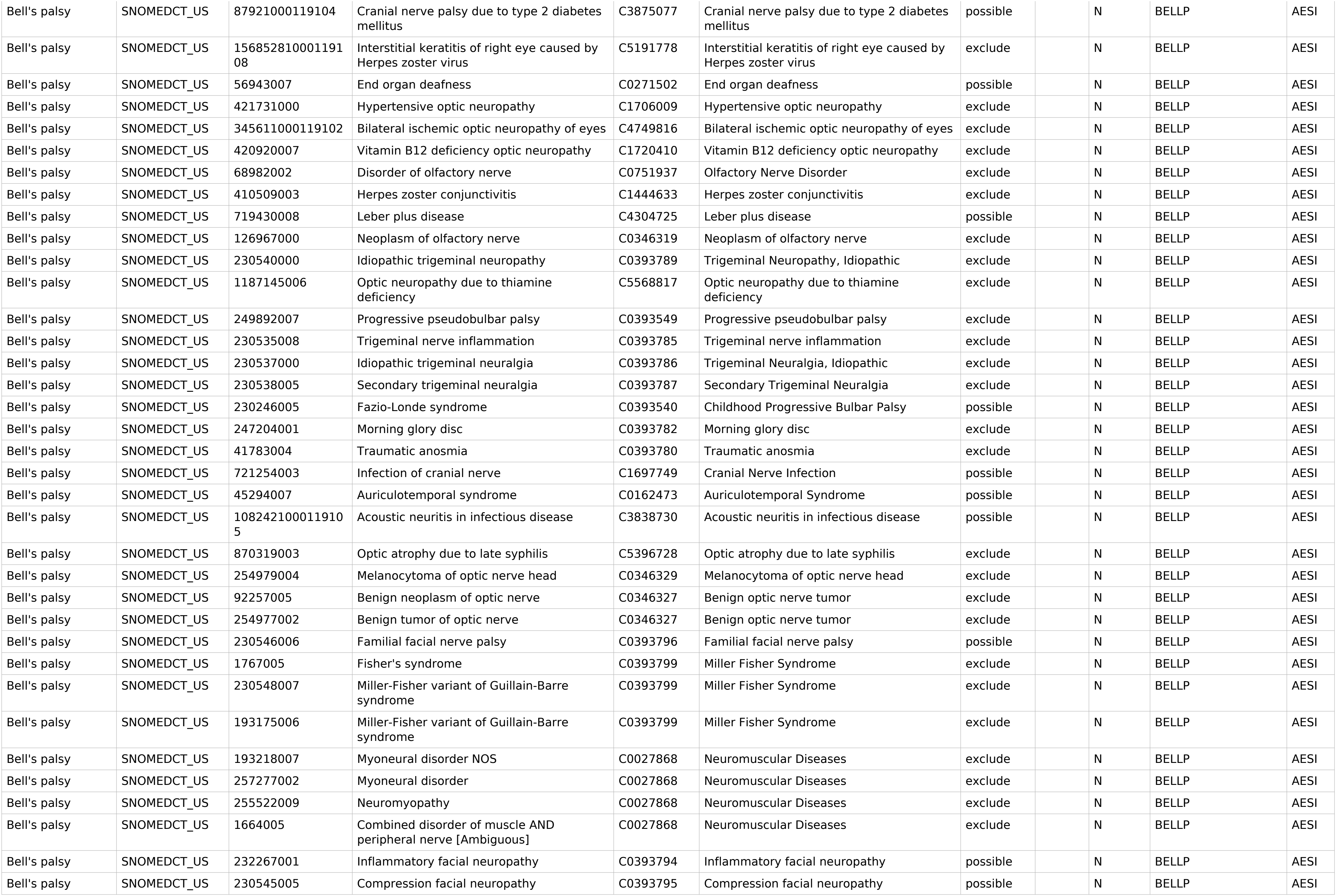
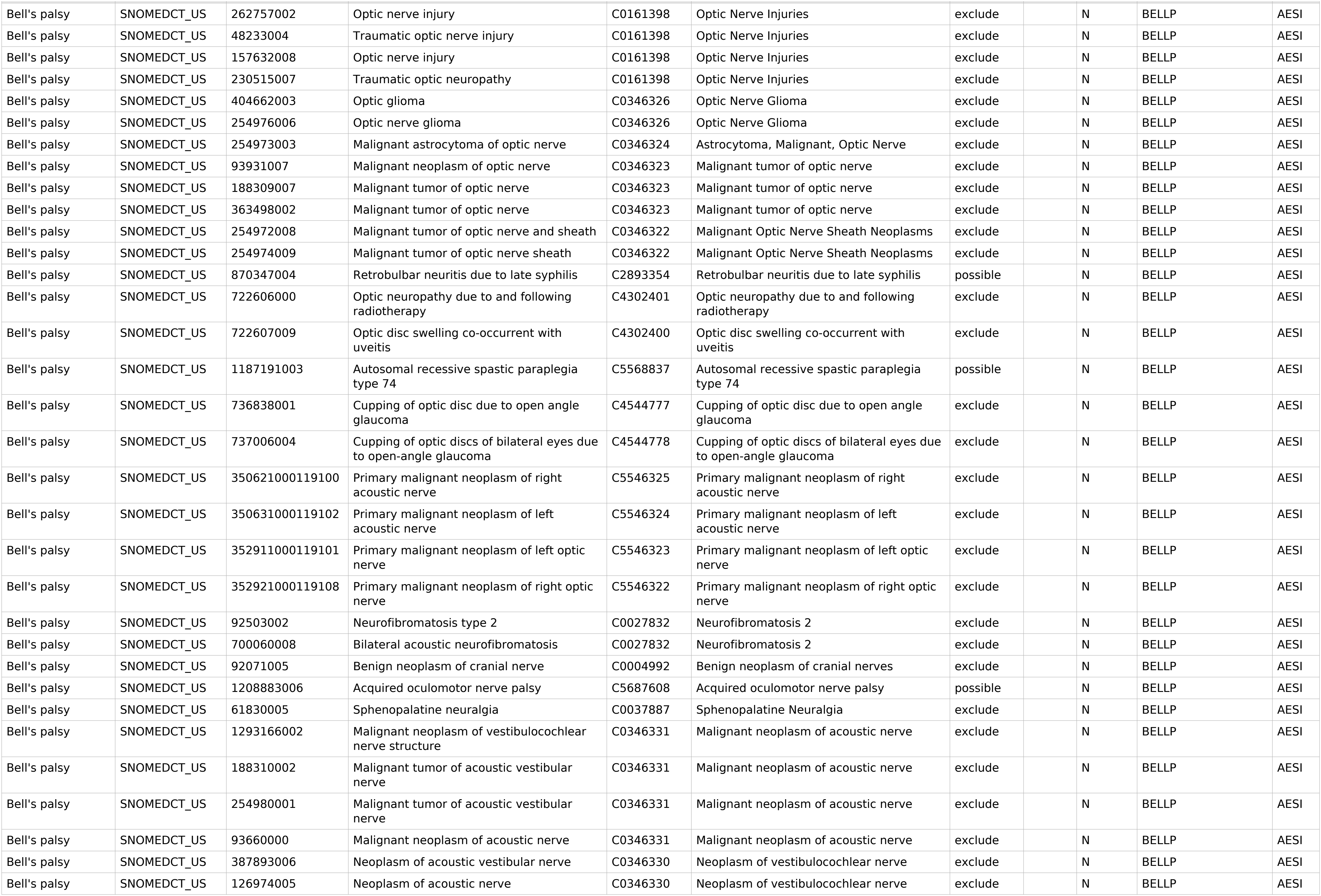
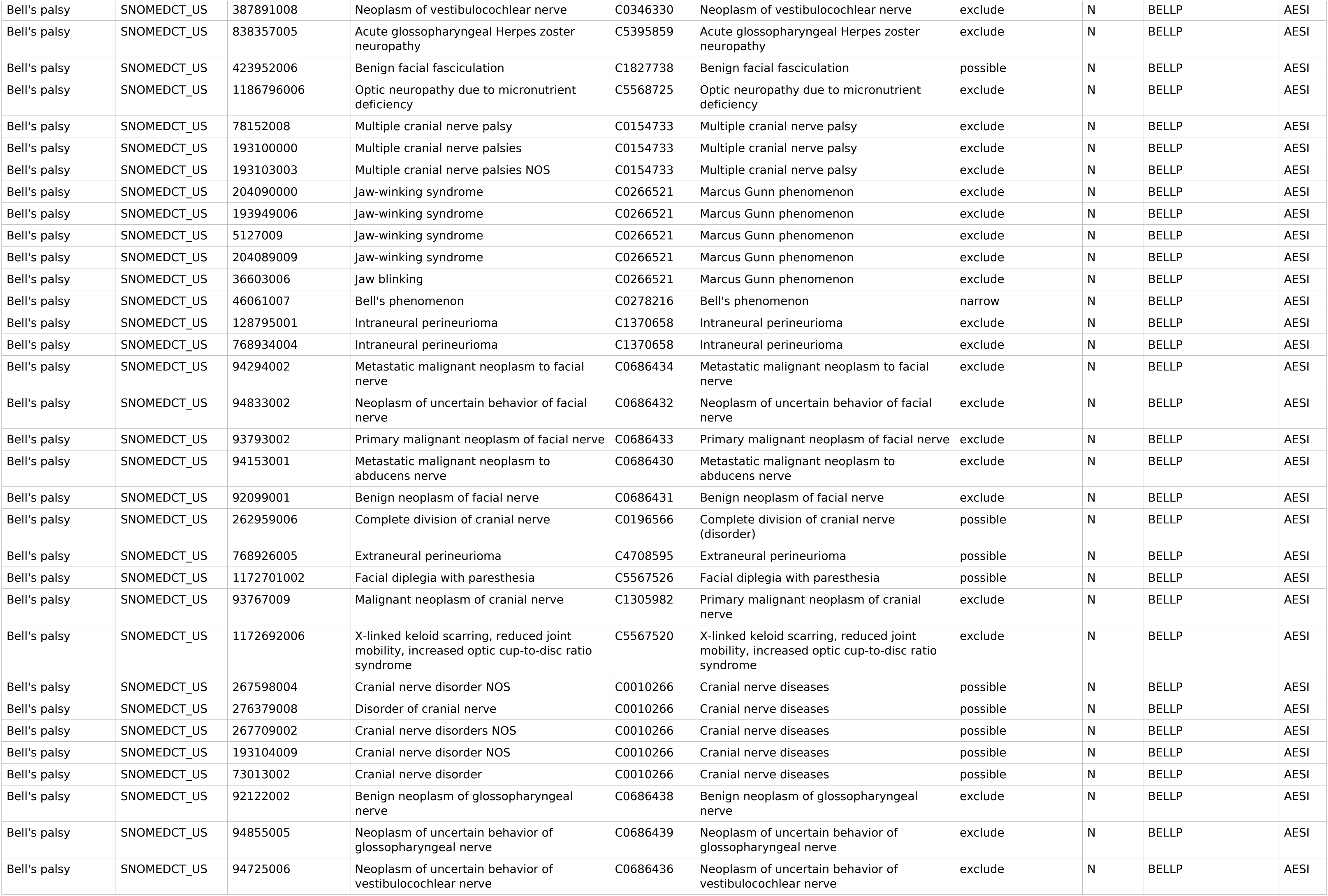
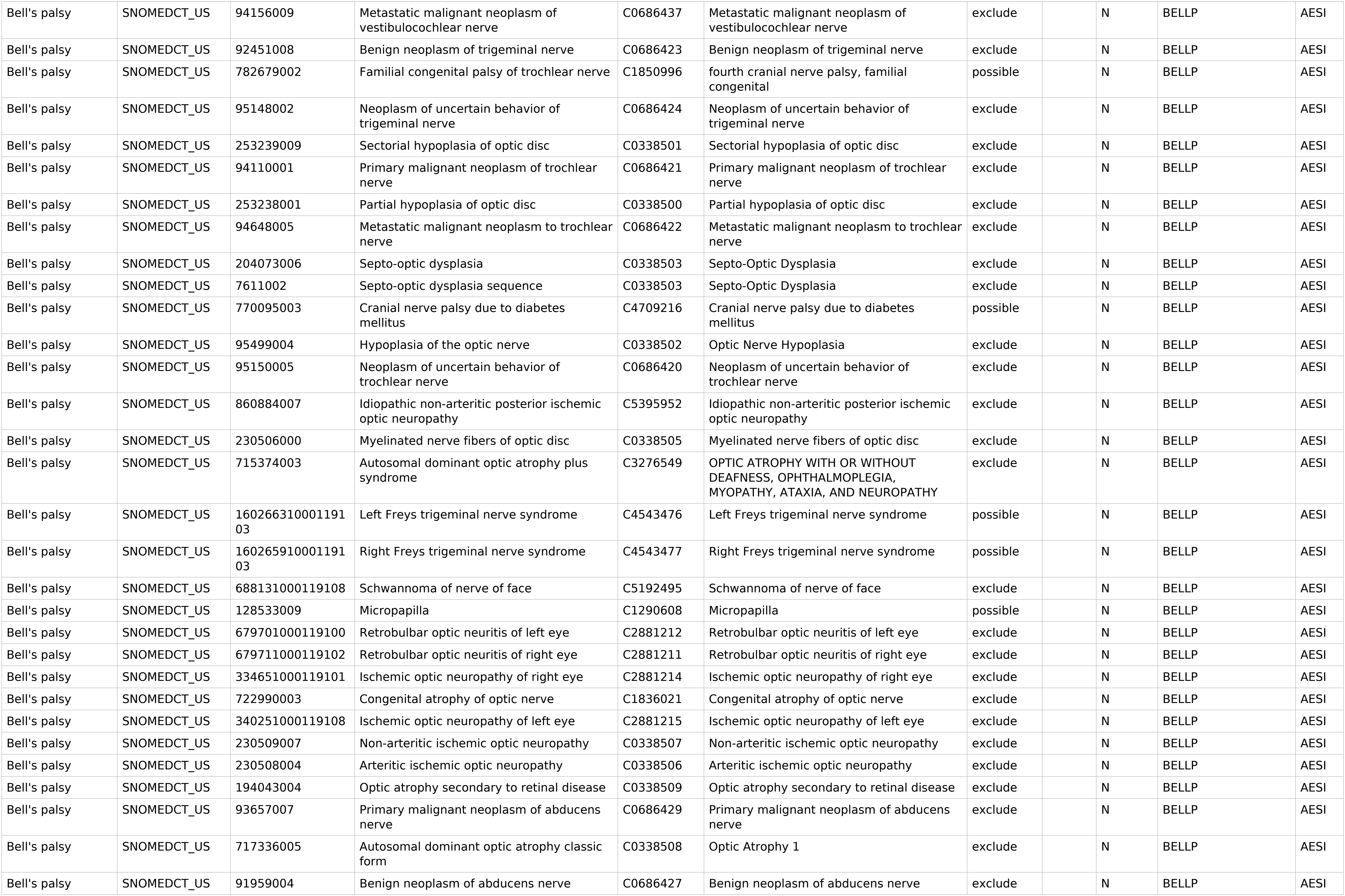
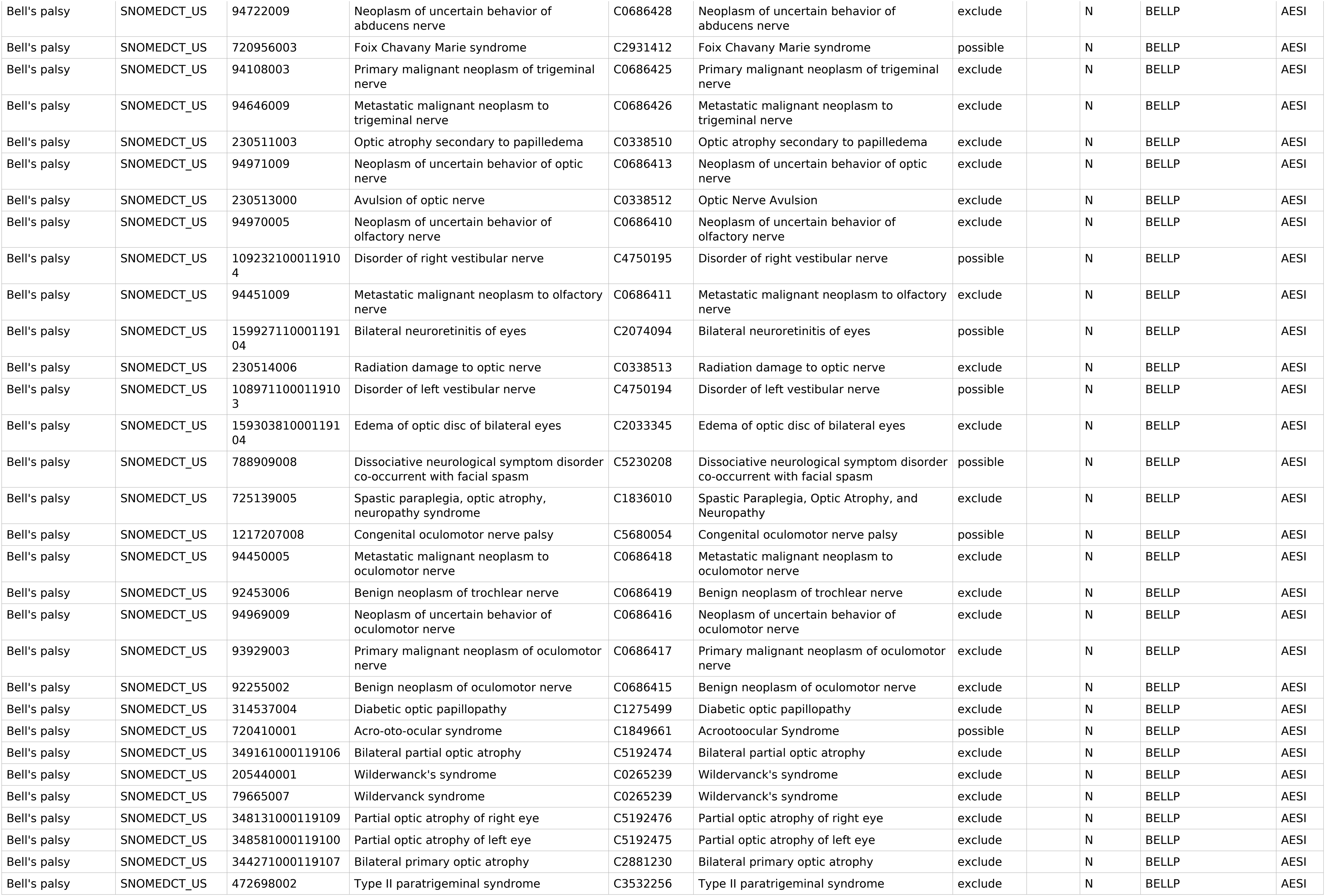
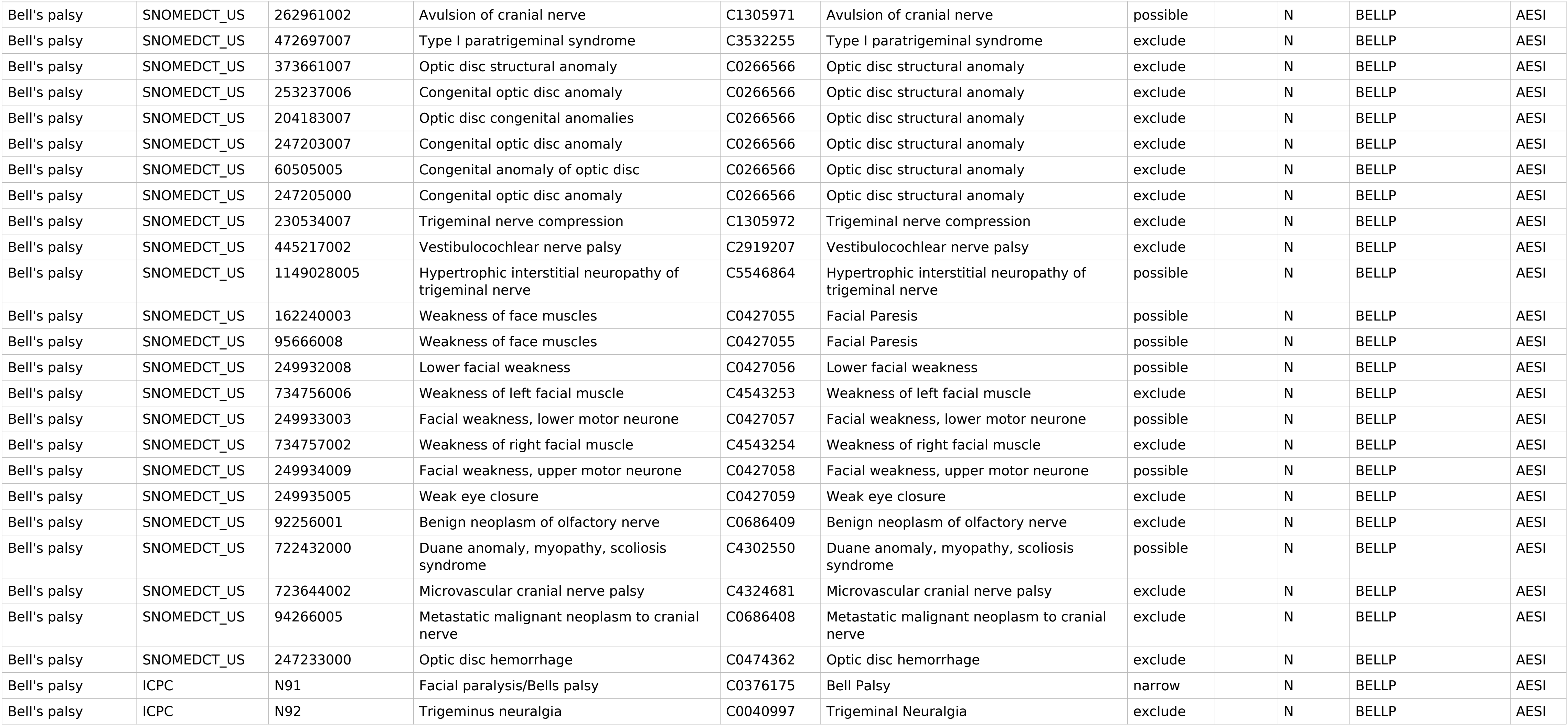

